# Attracting the next generation of hospital pharmacists: a cross-sectional survey of pharmacy students’ career intentions, motivators and barriers in 35 European countries

**DOI:** 10.64898/2026.11.26.26369045

**Authors:** Petr Horák, Darija Kuruc Poje, Roisin O’Hare, Nenad Miljković, Lilian M. Azzopardi, Carlo Polidori, Dominika Pinterová, Nina Wissing, András Süle, Josef Malý

**Affiliations:** Motol and Homolka University Hospital, Hospital Pharmacy Motol, Prague, Czech Republic; Department of Social and Clinical Pharmacy, Faculty of Pharmacy in Hradec Králové, Charles University, Czech Republic; Hospital Pharmacy, General Hospital Dr Tomislav Bardek, Koprivnica, Croatia; European Association of Hospital Pharmacists, Brussels, Belgium; Southern Health and Social Care Trust, Northern Ireland, UK; Queen’s University Belfast, UK; Hospital Pharmacy, Institute of Orthopaedics Banjica, Belgrade, Serbia; Department of Pharmacy, Faculty of Medicine and Surgery, University of Malta, Msida, Malta; Unit of Experimental Medicine and Public Health, University of Camerino, Italy; European Pharmaceutical Students’ Association (EPSA), Brussels, Belgium; Péterfy Hospital and Outpatient Clinic, Budapest, Hungary; University of Pécs, Faculty of Pharmacy, Pécs, Hungary

**Keywords:** hospital pharmacy, career choice, pharmacy students, health workforce, cross-sectional survey, Europe

## Abstract

**Objectives:** Workforce capacity limits hospital pharmacy services in Europe, yet multinational data on pharmacy students’ career intentions are lacking. We aimed to determine the proportion of European pharmacy students who consider a career in hospital pharmacy, what motivates them towards the sector, which barriers deter them, and how self-rated knowledge of the profession relates to their interest.

**Methods:** Cross-sectional online survey conducted by the European Association of Hospital Pharmacists and the European Pharmaceutical Students’ Association between April 2025 and January 2026 among pharmacy students and pharmacists within 2 years of graduation. Outcomes included consideration of a hospital pharmacy career, likelihood of choosing it and its attractiveness (1–10), importance of eight sector-specific motivators, and agreement with ten barriers (1–5). Groups were compared using Welch’s analysis of variance and Kruskal–Wallis tests, and items within a block with repeated-measures analysis of variance.

**Results:** 883 respondents from 35 countries took part. 57% (n=503) were considering a career in hospital pharmacy, 29% (n=254) were unsure, and 14% (n=126) were not; mean likelihood was 6.64 and attractiveness 7.01. Job stability (4.44), professional growth (4.33) and influence on patient care (4.29) were the most important motivators. Inadequate pay (3.31), feeling inadequately prepared (3.27), and inflexible working (3.24) were the strongest barriers; no access to patients (2.66) and no clear career pathway (2.70) were the weakest. Likelihood rose from 4.57 to 8.20 across levels of self-rated knowledge (η^2^=0.11), the largest effect observed. In Southeastern Europe, only 41% were considering the sector, and likelihood was lowest (5.68 vs 6.64–7.23; η^2^=0.04).

**Conclusions:** Few students reject hospital pharmacy, but many appear not to know it well enough to choose it. Universities and hospitals should help them get to know the role through teaching, placements and preparation for practice, and offer more flexible working.

**Key messages:** *What is already known on this topic:*

- Workforce capacity is the most frequently cited barrier to implementing the European Statements of Hospital Pharmacy, and the profession attributes weak recruitment to low student awareness, but multinational student data are lacking.

*What this study adds:*

- In this first multinational European survey (883 respondents, 35 countries), 57% of pharmacy students were considering hospital pharmacy, and the undecided (29%) outnumbered those who rejected it (14%) two to one.
- Pay, preparedness and inflexible working deterred students most and the content of the work least, while self-rated knowledge of the role was more strongly associated with interest than any other variable.

*How this study might affect research, practice or policy:*

- Teaching students what hospital pharmacists do and offering high-quality hospital placements could help the undecided choose hospital pharmacy; more flexible working is a step employers can take without waiting for pay to change.

## Introduction

The European Statements of Hospital Pharmacy describe the hospital pharmacist as both the guardian of the medicines supply chain and an integrated member of the clinical team [1]. Delivering these services requires a sufficient, qualified workforce. In EAHP’s 2022/23 investigation of 653 hospital pharmacies in 35 countries, fewer than 60% of responses were positive for eight of the fifteen questions on clinical pharmacy services, and limited capacity was the most commonly cited reason [2].

Hospital pharmacists see the problem as starting before graduates reach the hospital. More than half of the hospital pharmacy associations responding to EAHP’s country reports (53%) said that most graduates in their country do not enter hospital pharmacy directly, citing lack of awareness of the profession as the main reason [2]. Demand keeps rising: populations age, therapies grow more complex, and medicine shortages add to the workload [3]. The WHO European Region has 6.9 pharmacists per 10 000 population [4], only 10% of the world’s pharmacists work in hospitals [5], and the number of pharmacy graduates in Europe grew by 3% between 2010 and 2020 [6]. EAHP’s position paper on the hospital pharmacy workforce therefore called for attracting more students into hospital pharmacy, clear career pathways, exposure to hospital pharmacy during undergraduate studies, and active promotion of and advocacy for the profession [3,7].

Evidence on how students themselves view hospital pharmacy as a career is limited. Most studies of pharmacy students’ career choice come from single countries, many outside Europe, and treat hospital pharmacy as one destination among several [8–10]; the few multinational surveys are global in scope and do not analyse hospital pharmacy or Europe separately [11]. European studies use different outcomes: in Great Britain, two-thirds of students intended to enter practice straight after training [12]; in Ireland, 11% intended to work in hospital pharmacy against 57% in community pharmacy [13]; and in England and Wales, 84% of applicants ranked a hospital training programme first [14]. Direct experience weighs heavily in these decisions [13,15,16]. To our knowledge, no multinational European study has examined students’ orientation towards hospital pharmacy.

We therefore surveyed pharmacy students across Europe to determine the proportion considering a career in hospital pharmacy, what motivates them towards the sector, the barriers that deter them, the association between self-rated knowledge of the profession and their interest, and how these differ between European regions.

## Methods

### Design and setting

This was a cross-sectional, multinational online survey conducted jointly by the European Association of Hospital Pharmacists (EAHP) and the European Pharmaceutical Students’ Association (EPSA). Reporting follows the Consensus-Based Checklist for Reporting of Survey Studies (CROSS; online supplementary file 2) [17] and STROBE [18]. Further sections of the same survey (information sources, perceived sufficiency of information and hospital placements) will be reported in a companion paper.

### Questionnaire

An international team of hospital pharmacists, pharmacy students and academics from the EAHP Hospital Pharmacy Workforce Expert Panel, the EAHP Board and EPSA developed the questionnaire and revised it over several rounds between December 2024 and April 2025. Before release, representatives of EPSA and EAHP tested the online form (January 2025), and their feedback was incorporated. Its items were developed for this study and not psychometrically validated. It was administered in English on the Jotform platform (online supplementary file 1). This paper uses the following items: demographics; the importance of ten general career drivers, derived from the job-quality determinants in the European Commission’s action plan [19] and the career-choice literature (1 = not at all important, 5 = very important); consideration of a hospital pharmacy career after graduation (four ordered categories plus “Not sure”); likelihood of choosing hospital pharmacy and its overall attractiveness (1–10); self-rated knowledge of the hospital pharmacist’s role (five levels from “None” to “Very good”); the importance of eight motivators specific to hospital pharmacy (1–5); and agreement with ten statements describing barriers (1 = strongly disagree, 5 = strongly agree).

### Participants and recruitment

The target population comprised pharmacy students at European universities and pharmacists within 2 years of graduation. Eligibility was defined by the country of study, selected from a list of European countries; nationality was not restricted. A self-selected convenience sample was recruited through EPSA member associations, EPSA communication channels and events, with support from national and local student associations. Participation was voluntary and anonymous, and no incentives were offered. Data were collected from 21 April 2025 to 8 January 2026. A test record and one repeated submission (identical answers submitted a week apart; the earlier record was kept) were removed. No sample size was calculated in advance; all valid responses were analysed. Submissions were not restricted by IP address or device, so that students sharing a university network could take part.

### Grouping variables

All comparisons used the country of study rather than the country of origin, to reflect the education system in which students were trained. Countries were grouped into regions according to the classification formerly used by the CIA World Factbook (online supplementary file 5); Northern (n=2) and Southwestern Europe (n=11) were excluded from regional comparisons because of small numbers, Cyprus was assigned to Southern and Georgia to Eastern Europe. Country comparisons were restricted to the eight countries with at least 30 respondents (online supplementary file 3). Self-rated knowledge is used here as a predictor only; its regional distribution is reported in the companion paper **(Horák P, et al**., **unpublished data)**.

#### Ethics and patient and public involvement

The survey was anonymous and collected no directly identifying data; respondents were told that their answers would be used for research only. Responses were collected and stored on Jotform’s European servers (eu.jotform.com; Frankfurt, Germany), in an account protected by two-factor authentication and accessible only to the investigators; IP addresses recorded by the platform were not exported or analysed. The Ethics Committee of the University Hospital Motol and 2nd Faculty of Medicine, Charles University in Prague, reviewed the project and decided that formal approval was not required because the study did not collect health-related data and was anonymous and non-interventional (reference No. EK-127/25, 16 April 2025). Pharmacy students, through EPSA, were involved in the design and distribution of the questionnaire.

#### Statistical analysis

The objectives and design were set out in a study plan written before data collection (January 2025) and reviewed by EAHP and EPSA; the statistical analyses were specified after data collection and were not preregistered. The plan and all deviations from it are available on OSF (https://doi.org/10.17605/OSF.IO/GB69H). Rating scales were treated as quasi-interval [20]. Gender groups were compared with Welch’s t-test, and regions, countries and knowledge levels with Welch’s analysis of variance (ANOVA), because group sizes were unbalanced (62–430 for regions) [21], followed by Games–Howell post-hoc tests. Ordinal outcomes (consideration, knowledge) were analysed with Mann–Whitney and Kruskal–Wallis tests, excluding “Not sure” answers, with Dunn–Bonferroni post-hoc comparisons [22]. Items within the drivers, the motivators and the barriers were compared with repeated-measures ANOVA (Greenhouse–Geisser correction) and Holm-adjusted paired t-tests. Regional differences in likelihood and attractiveness were also modelled with linear regression adjusted for self-rated knowledge (HC3 robust standard errors). The pairwise comparisons between items and the adjusted models were added after the main results had been seen and are exploratory. Associations were quantified with Spearman’s rho.

Effect sizes were Cohen’s d, η^2^, partial η^2^ and ε^2^. Every parametric comparison was repeated with a non-parametric counterpart (Mann–Whitney, Kruskal–Wallis or Wilcoxon signed-rank tests; Dwass–Steel–Critchlow–Fligner pairwise comparisons). The significance level was 0.05 (two-tailed), without correction across outcomes; results with p>0.01 and a small effect (η^2^≤0.03 or d<0.20) are described as tentative.

Missing answers were not imputed, and each analysis used all respondents who answered the items concerned (for repeated measures, every item of the block); no weighting was applied. Analyses were run in R 4.6.1 [23]; packages are listed in online supplementary file 4.

## Results

### Sample

We received 883 valid responses from students of 35 countries (table 1). Most respondents were women (76%) and aged 20–25 years (76%). The largest group studied in Central Europe (49%), and Czechia, Hungary, Italy and the United Kingdom were the most represented countries of study. 128 respondents (14%) studied outside their country of origin (online supplementary file 5).

**Table 1.**
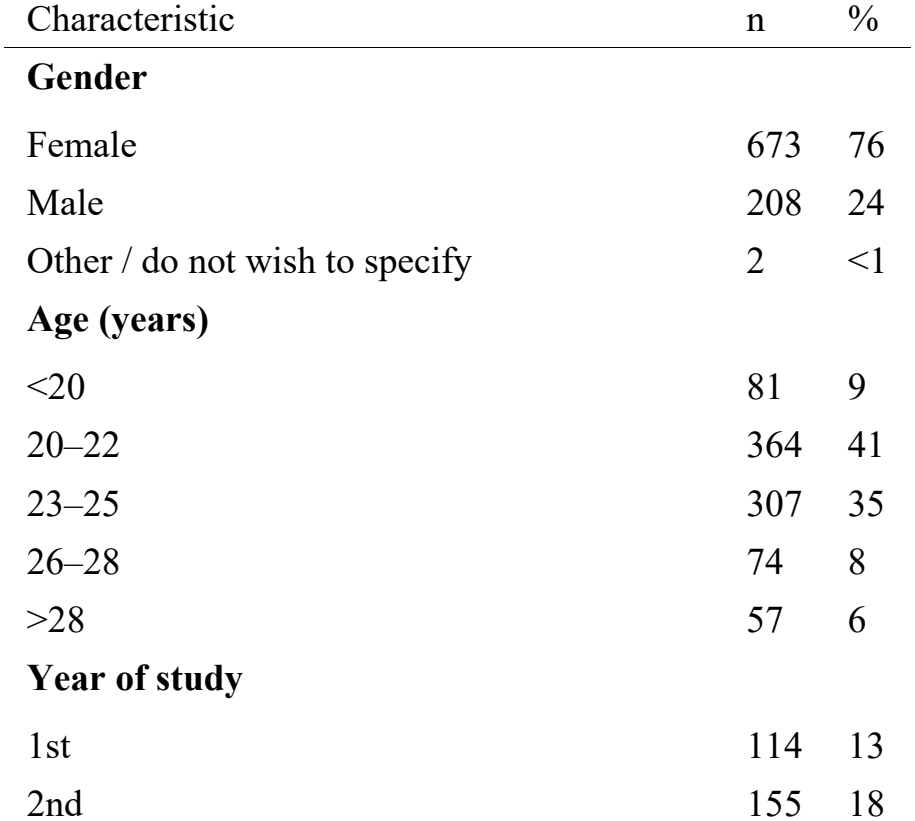
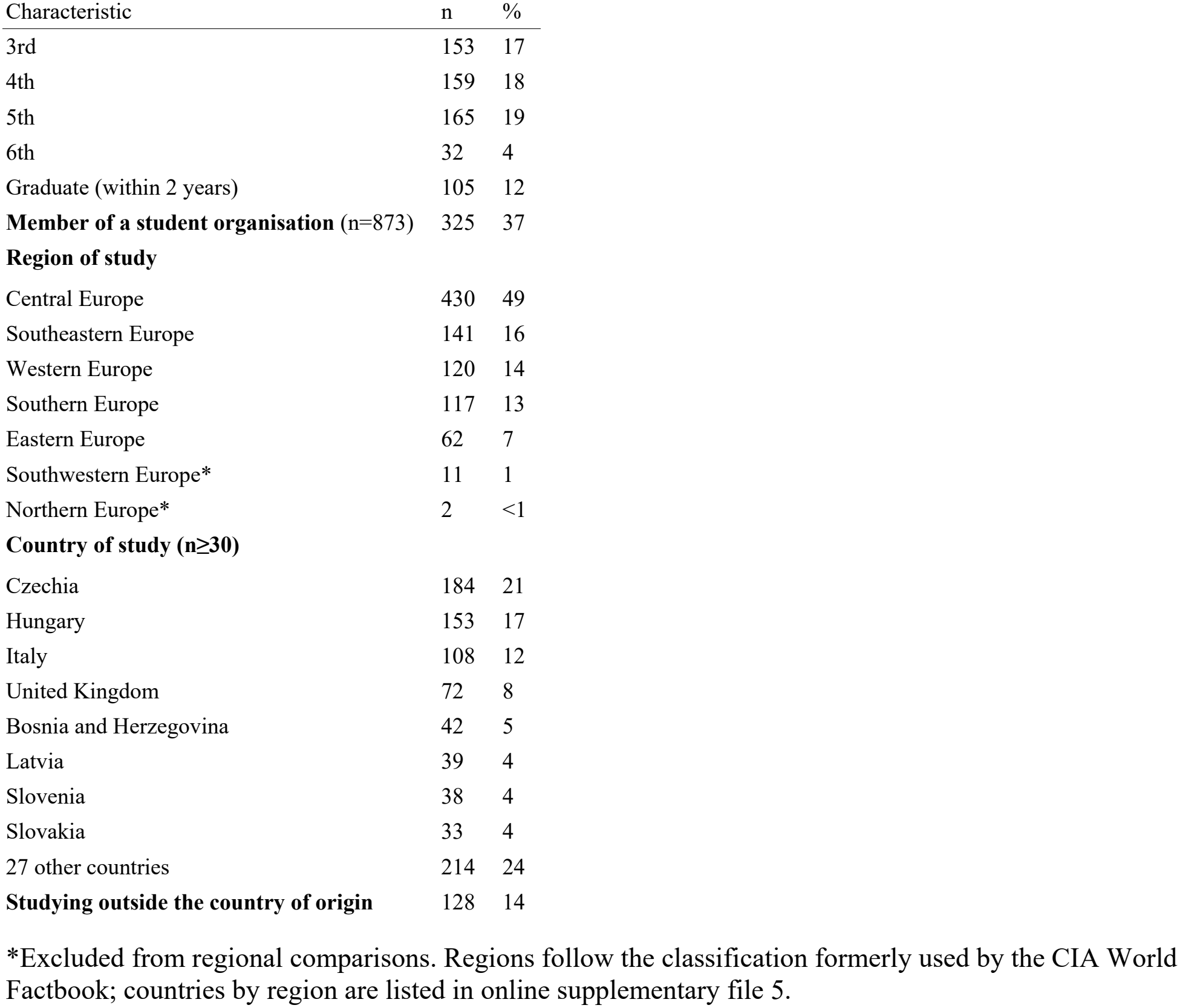
Characteristics of the respondents (n=883)

| Characteristic | n | % |
|---|---|---|
| **Gender** |  |  |
| Female | 673 | 76 |
| Male | 208 | 24 |
| Other / do not wish to specify | 2 | <1 |
| **Age (years)** |  |  |
| <20 | 81 | 9 |
| 20–22 | 364 | 41 |
| 23–25 | 307 | 35 |
| 26–28 | 74 | 8 |
| >28 | 57 | 6 |
| **Year of study** |  |  |
| 1st | 114 | 13 |
| 2nd | 155 | 18 |
| Characteristic | n | % |
| 3rd | 153 | 17 |
| 4th | 159 | 18 |
| 5th | 165 | 19 |
| 6th | 32 | 4 |
| Graduate (within 2 years) | 105 | 12 |
| **Member of a student organisation** (n=873) | 325 | 37 |
| **Region of study** |  |  |
| Central Europe | 430 | 49 |
| Southeastern Europe | 141 | 16 |
| Western Europe | 120 | 14 |
| Southern Europe | 117 | 13 |
| Eastern Europe | 62 | 7 |
| Southwestern Europe* | 11 | 1 |
| Northern Europe* | 2 | <1 |
| **Country of study (n≥30)** |  |  |
| Czechia | 184 | 21 |
| Hungary | 153 | 17 |
| Italy | 108 | 12 |
| United Kingdom | 72 | 8 |
| Bosnia and Herzegovina | 42 | 5 |
| Latvia | 39 | 4 |
| Slovenia | 38 | 4 |
| Slovakia | 33 | 4 |
| 27 other countries | 214 | 24 |
| **Studying outside the country of origin** | 128 | 14 |

\*Excluded from regional comparisons. Regions follow the classification formerly used by the CIA World Factbook; countries by region are listed in online supplementary file 5.

### Interest in a hospital pharmacy career

57% of respondents (n=503) were considering a career in hospital pharmacy (29% “Yes, definitely”, 28% “Rather yes”), 29% (n=254) were unsure and 14% (n=126) were not (figure 1). Mean likelihood of choosing hospital pharmacy was 6.64 (95% CI 6.48 to 6.80) and mean attractiveness 7.01 (95% CI 6.87 to 7.15); the two correlated strongly (rho=0.69). Men and women did not differ in consideration, likelihood or attractiveness (all p≥0.48).

**Figure 1.**
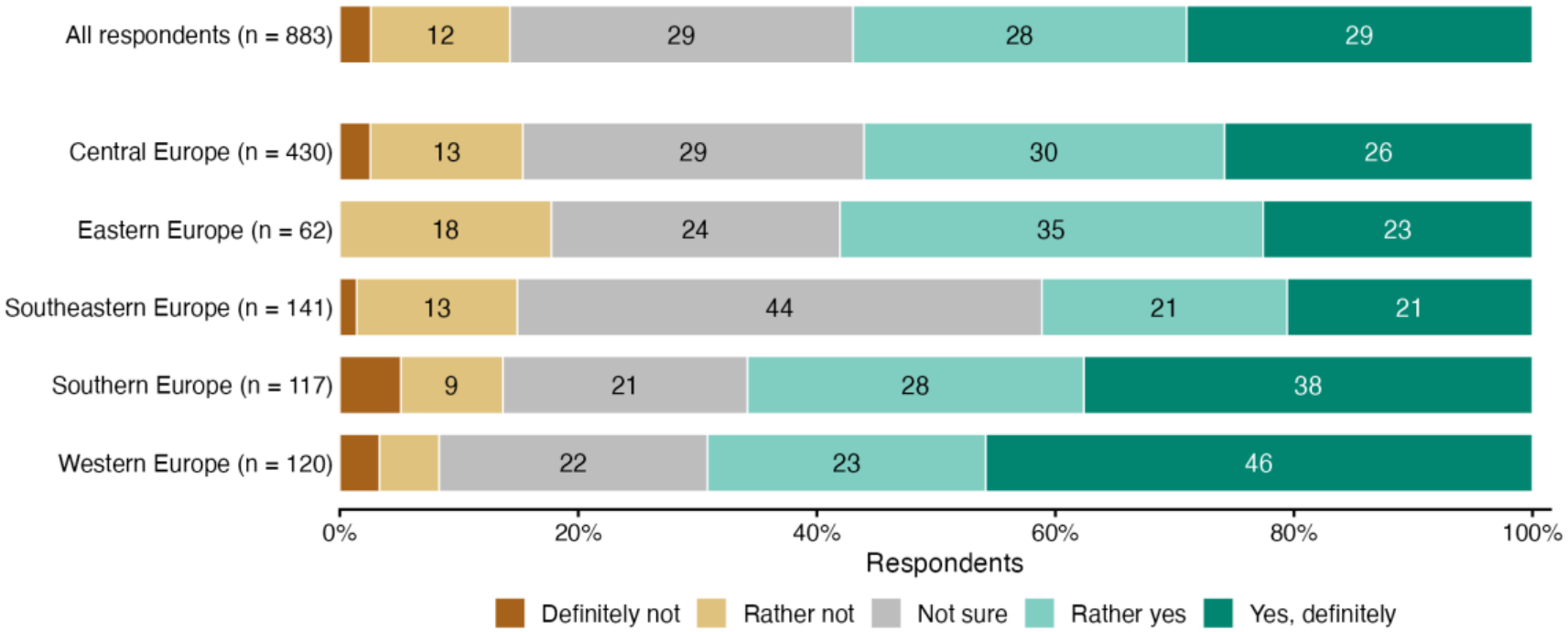
Consideration of a career in hospital pharmacy, all respondents (n=883) and by region of study. Percentages of respondents; values below 6% are not printed. “All respondents” includes 13 respondents from Northern and Southwestern Europe.

Consideration ranged from 69% in Western Europe to 41% in Southeastern Europe, where 44% were unsure (figure 1), and differed between regions (H(4)=18.65, p<0.001, ε^2^=0.03): Western Europe ranked above Central, Eastern and Southeastern Europe. Likelihood differed more clearly (Welch F(4, 249.74)=9.28, p<0.001, η^2^=0.04): Southeastern Europe (mean 5.68) was below every other region (6.64– 7.23; table 3) and remained 0.9 to 1.4 points below them after adjustment for self-rated knowledge (partial η^2^=0.03; online supplementary file 4). Attractiveness differed less (Welch F(4, 243.92)=3.48, p=0.009, η^2^=0.02); only Southern (7.59) and Southeastern Europe (6.54) differed (p=0.002).

### What students look for

Among general career drivers, personal interests (4.49) ranked highest and the influence of family and peers (2.50) far below all others (table 2). All eight motivators were rated important (means 4.13–4.44), led by job stability (4.44), professional growth and specialisation (4.33) and the opportunity to influence patient care (4.29); differences between motivators were small (partial η^2^=0.02). Women attached more importance than men to job stability (4.49 vs 4.32, d=0.21), influence on patient care (4.35 vs 4.09, d=0.27) and the hospital work environment (4.21 vs 3.95, d=0.26).

**Table 2.** Importance of motivators specific to hospital pharmacy and of general career drivers (1 = not at all important, 5 = very important)

| Item | n | Mean (SD) | 95% CI |
|---|---|---|---|
| **Motivators specific to hospital pharmacy** |  |  |  |
| Job stability | 873 | 4.44 (0.80) | 4.39 to 4.50 |
| Professional growth, specialisation, further education | 871 | 4.33 (0.89) | 4.27 to 4.39 |
| Opportunity to influence patient care | 869 | 4.29 (0.93) | 4.23 to 4.35 |
| Work with other healthcare professionals and multiprofessional teams | 871 | 4.20 (0.97) | 4.14 to 4.26 |
| Access to modern technology and pharmaceuticals | 873 | 4.17 (0.95) | 4.11 to 4.23 |
| Salary | 873 | 4.17 (0.97) | 4.10 to 4.23 |
| Work environment in the hospital | 869 | 4.15 (1.01) | 4.08 to 4.22 |
| Diverse work activities | 873 | 4.13 (0.88) | 4.07 to 4.19 |
| **General career drivers** |  |  |  |
| Personal interests and passions | 883 | 4.49 (0.79) | 4.44 to 4.54 |
| Working conditions | 883 | 4.35 (0.83) | 4.30 to 4.41 |
| Skills and abilities | 883 | 4.34 (0.81) | 4.29 to 4.40 |
| Economic factors | 883 | 4.29 (0.86) | 4.23 to 4.34 |
| Work–life balance | 883 | 4.21 (0.93) | 4.15 to 4.27 |
| Career advancement opportunities | 883 | 4.13 (0.93) | 4.07 to 4.19 |
| Social impact and values | 883 | 4.10 (0.96) | 4.04 to 4.16 |
| Job market demand | 883 | 3.94 (0.99) | 3.87 to 4.01 |
| Item | n | Mean (SD) | 95% CI |
| Educational opportunities | 883 | 3.79 (1.10) | 3.72 to 3.86 |
| Influence of family and peers | 883 | 2.50 (1.30) | 2.41 to 2.58 |

Repeated-measures ANOVA, Greenhouse–Geisser corrected: motivators F(5.85, 5016.65)=16.94, p<0.001, partial η<sup>2</sup>=0.02 (n=858 with all eight items); drivers F(7.07, 6238.25)=390.16, p<0.001, partial η<sup>2</sup>=0.31. Means are based on all respondents who answered each item; the repeated-measures ANOVA and the pairwise comparisons use respondents who answered every item of the block (motivators n=858), so their means can differ by 0.01.

### Barriers

Mean agreement with the ten barriers lay between 2.66 and 3.31 (figure 2) and differed between statements (partial η^2^=0.05). Holm-adjusted paired t-tests separated three tiers: barriers within a tier did not differ, and all pairs across tiers differed except lack of information versus inflexible working. The top tier comprised inadequate pay (3.31), feeling inadequately prepared for the practical demands of hospital pharmacy (3.27) and insufficiently flexible working (3.24); lack of information about the job, preference for other pharmacy sectors, stress and a demanding residency or specialisation programme formed a middle tier (3.00–3.09). The lowest tier concerned the content of the profession: fewer opportunities for professional growth (2.74), no clear career pathway (2.70) and no access to patients and clinical activities (2.66). Men agreed more strongly than women that the career pathway is unclear (2.95 vs 2.62, d=0.28, p<0.001) and, tentatively, that growth opportunities are fewer (2.90 vs 2.69, d=0.17, p=0.034).

**Figure 2.**
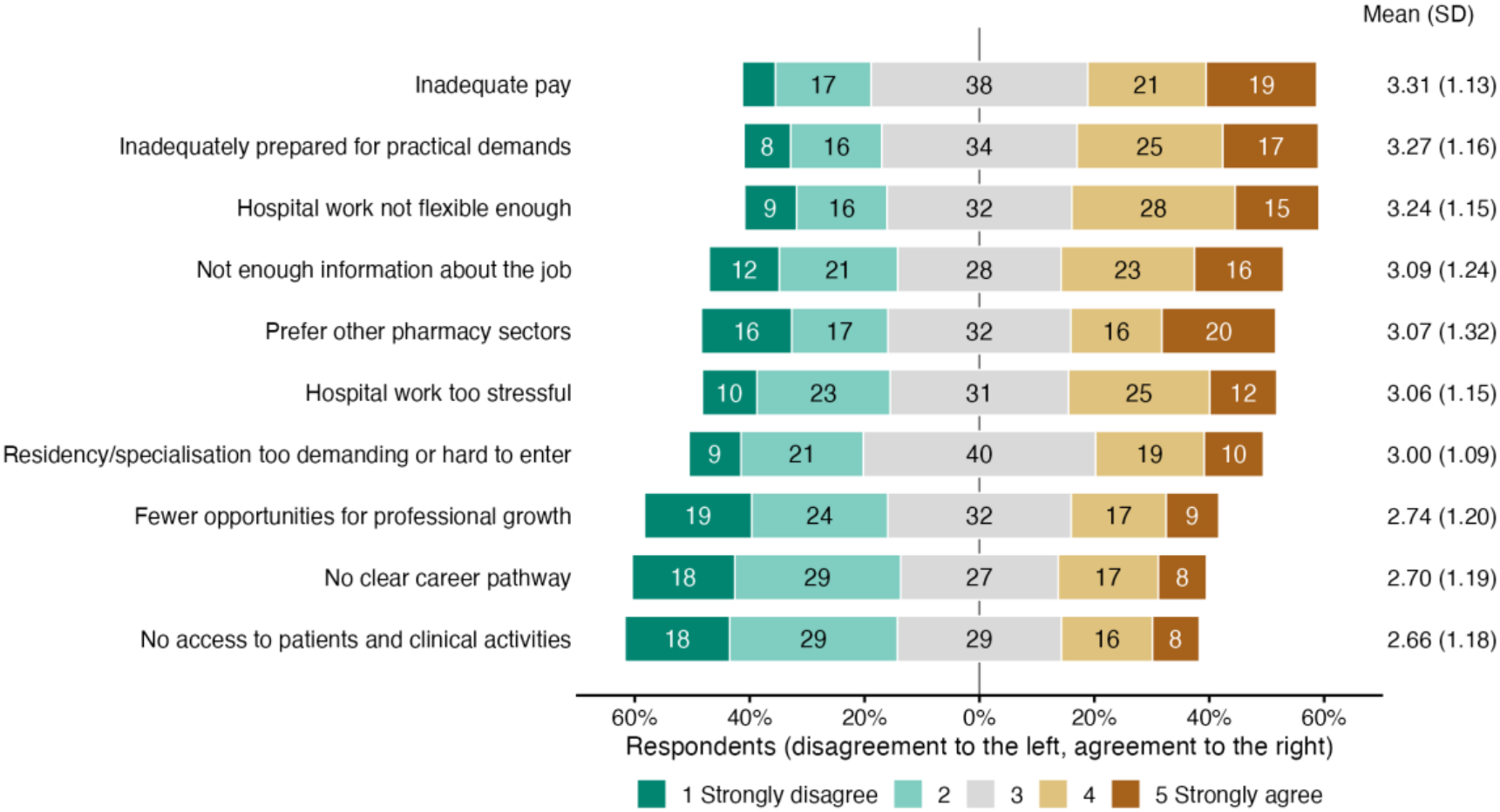
Agreement with ten statements describing possible barriers to a career in hospital pharmacy (n=883; 1 = strongly disagree, 5 = strongly agree). Bars are centred on the scale midpoint; statements are ordered by mean agreement. Full wording: Inadequate pay = ‘The pay in hospital pharmacies is inadequate.’; Inadequately prepared = ‘I feel inadequately prepared for the practical demands of hospital pharmacy.’; Not flexible enough = ‘Hospital work is not flexible enough (working hours, shifts, less opportunity for remote working).’; Not enough information = ‘I do not have enough information about what the job of a hospital pharmacist entails.’; Prefer other sectors = ‘I prefer to work in other pharmacy sectors (community pharmacy, industry and others).’; Too stressful = ‘Working in a hospital is too stressful.’; Residency = ‘The residency programme/specialisation programme is too demanding and/or too difficult to enroll in.’; Fewer opportunities for growth = ‘Hospital pharmacy offers fewer opportunities for professional growth.’; No clear career pathway = ‘I do not see a clear career pathway/progression path in the hospital pharmacy sector.’; No access to patients = ‘I do not see access to the patient and clinical activities of a hospital pharmacist.’

### Knowledge of the profession and interest

393 respondents (45%) rated their knowledge of the hospital pharmacist’s role as good or very good, 353 (40%) as average and 137 (16%) as low or none. Self-rated knowledge showed the largest effect (figure 3): mean likelihood rose from 4.57 among respondents with no knowledge to 8.20 among those with very good knowledge (Welch F(4, 87.39)=25.36, p<0.001, η^2^=0.11), and attractiveness from 5.29 to 7.95 (η^2^=0.06). Knowledge correlated with consideration (rho=0.29, 95% CI 0.22 to 0.36; n=629), likelihood (rho=0.34) and attractiveness (rho=0.25; all p<0.001). Agreement that one lacks information about the job (rho=−0.14, p<0.001) or feels inadequately prepared (rho=−0.11, p=0.004) was negatively associated with consideration.

**Figure 3.**
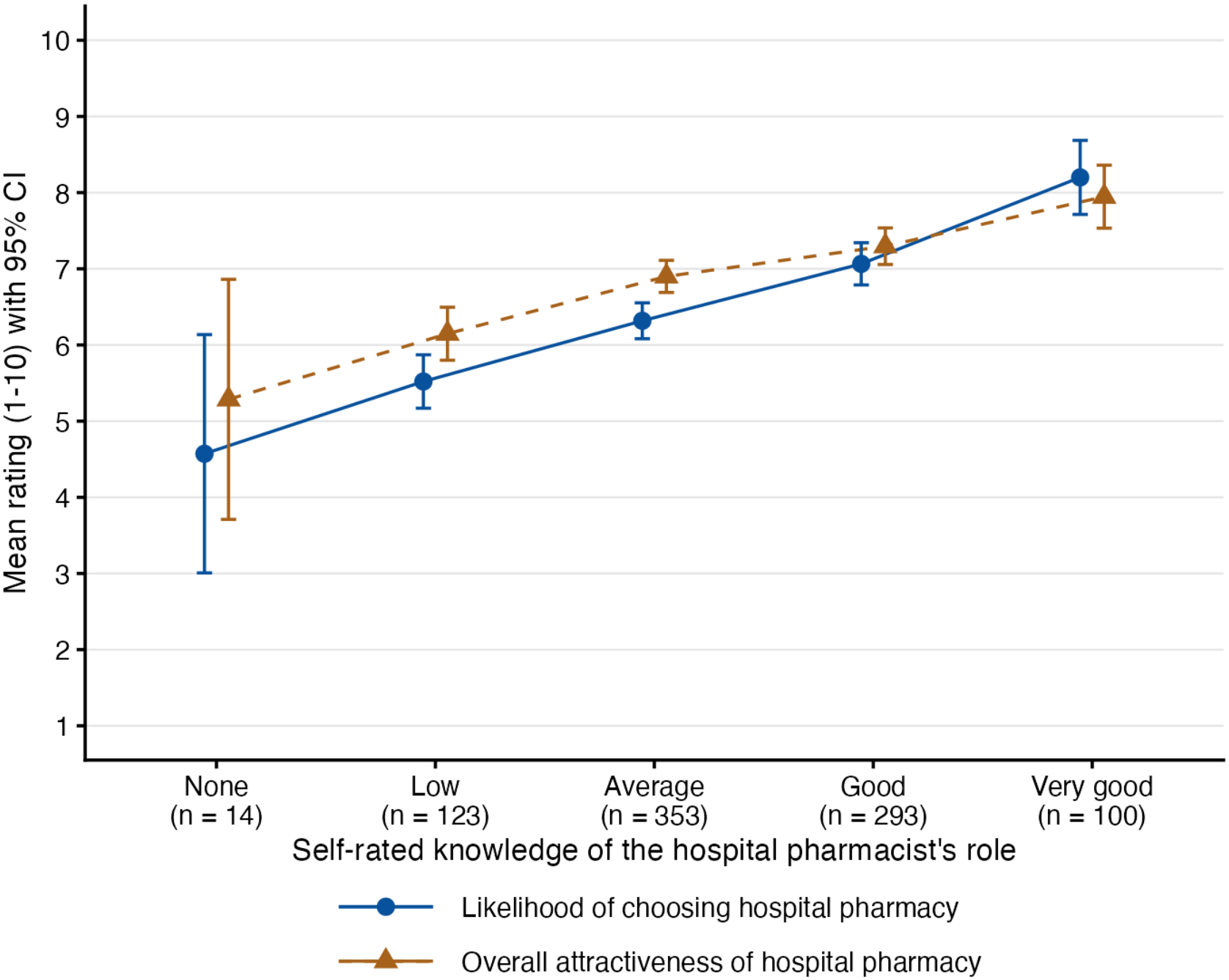
Mean likelihood of choosing hospital pharmacy and mean perceived attractiveness (both 1–10) by self-rated knowledge of the hospital pharmacist’s role. Error bars are 95% CIs; the “None” group has 14 respondents. Spearman’s rho with knowledge: likelihood 0.34, attractiveness 0.25.

### Regional differences in motivators and barriers

Six barriers and one motivator differed across regions with η^2^ of at least 0.03 (table 3). Western Europe had the lowest agreement with all six barriers, most clearly for fewer growth opportunities (2.18; η^2^=0.054) and no access to patients (2.09; η^2^=0.048), on which it differed from all four other regions. The motivator was access to modern technology, which mattered least in Western and most in Eastern Europe (η^2^=0.046). Salary as a motivator mattered least in Western Europe (3.89) and most in Eastern (4.39) and Southeastern Europe (4.38), whereas agreement that pay is inadequate was lowest in Southern Europe (2.92). Between the eight largest countries, barrier effects were larger than between regions (η^2^ 0.03–0.08; online supplementary file 3). Non-parametric tests changed the conclusion of 6 of 56 regional and country comparisons, none concerning a barrier, likelihood or attractiveness.

**Table 3.** Interest in hospital pharmacy and items with a regional effect of η^2^≥0.03, by region of study (means unless stated)

| Outcome | Central (n=430) | Eastern (n=62) | Southeastern (n=141) | Southern (n=117) | Western (n=120) | Test | Effect size | Differing pairs |
|---|---|---|---|---|---|---|---|---|
| Considering a hospital pharmacy career, % | 56 | 58 | 41 | 66 | 69 | H(4)=18.65, p<0.001 | ε<sup>2</sup>=0.030 | W>C, E, SE |
| Likelihood of choosing hospital pharmacy (1–10) | 6.64 | 6.66 | 5.68 | 7.21 | 7.23 | F(4, 249.74)=9.28, p<0.001 | η<sup>2</sup>=0.041 | SE<C, E, S, W |
| Attractiveness of hospital pharmacy (1–10) | 7.02 | 7.03 | 6.54 | 7.59 | 7.00 | F(4, 243.92)=3.48, p=0.009 | η<sup>2</sup>=0.018 | S>SE |
| Barrier: fewer opportunities for professional growth | 2.70 | 2.94 | 3.18 | 2.78 | 2.18 | F(4, 246.23)=13.60, p<0.001 | η<sup>2</sup>=0.054 | W<C, E, SE, S; SE>C |
| Barrier: no access to patients and clinical activities | 2.67 | 2.98 | 2.96 | 2.68 | 2.09 | F(4, 251.07)=13.03, p<0.001 | η<sup>2</sup>=0.048 | W<C, E, SE, S |
| Motivator: access to modern technology and pharmaceuticals | 4.13 | 4.56 | 4.35 | 4.35 | 3.80 | F(4, 259.62)=11.94, p<0.001 | η<sup>2</sup>=0.046 | W<C, E, SE, S; E>C |
| Barrier: no clear career pathway | 2.73 | 3.13 | 2.87 | 2.57 | 2.20 | F(4, 248.01)=10.05, p<0.001 | η<sup>2</sup>=0.039 | W<C, E, SE; E>S |
| Barrier: inadequately prepared for practical demands | 3.29 | 3.55 | 3.52 | 3.16 | 2.79 | F(4, 248.36)=7.82, p<0.001 | η<sup>2</sup>=0.037 | W<C, E, SE |
| Barrier: prefer other pharmacy sectors | 3.13 | 3.06 | 3.48 | 2.75 | 2.70 | F(4, 248.65)=7.90, p<0.001 | η<sup>2</sup>=0.036 | W<C, SE; S<C, SE; SE>C |
| Barrier: not enough information about the job | 3.10 | 3.05 | 3.40 | 3.19 | 2.60 | F(4, 247.90)=8.23, p<0.001 | η<sup>2</sup>=0.033 | W<C, SE, S |

C, Central; E, Eastern; SE, Southeastern; S, Southern; W, Western Europe. Consideration: Kruskal–Wallis test (“Not sure” excluded) with Dunn–Bonferroni comparisons. Other rows: Welch ANOVA with Games–Howell comparisons; motivators 1 = not at all important to 5 = very important; barriers 1 = strongly disagree to 5 = strongly agree. Items with smaller regional effects (η<sup>2</sup> 0.01–0.03) are listed in online supplementary file 4.

## Discussion

### Principal findings

More than half of the European pharmacy students in this survey were considering a career in hospital pharmacy, and the undecided outnumbered those who rejected it two to one. Students were deterred mostly by pay, feeling unprepared and inflexible working, and least by the content of the work. Self-rated knowledge of the hospital pharmacist’s role was more strongly associated with interest than any other variable, including region. Taken together, these findings suggest that few students reject hospital pharmacy, but many do not know it well enough to choose it.

### Unknown rather than unattractive

Three results support this interpretation. First, the weakest barriers concerned the substance of the profession: access to patients, a career pathway and professional growth. Second, the appeal of the sector was broad rather than selective, with all eight motivators rated important. Third, interest rose steadily with self-rated knowledge, from a likelihood of 4.57 to 8.20. These student data support the profession’s own view that hospital pharmacy suffers from low visibility among students [2], as did an earlier Serbian survey in which most final-year students were not sufficiently informed about it [24]. They are also consistent with evidence that early exposure to career pathways changes students’ plans, often by showing them paths they did not know existed [25], and that hospital rotations shape pharmacy students’ decisions about hospital residency training [16]. Because our design is cross-sectional, knowledge may follow interest as well as lead to it: students already drawn to hospital pharmacy may seek out information about it. Either way, the students who know the role best are the most interested in it.

The proportion considering hospital pharmacy (57%) is far higher than the 11% of Irish students who intended to work in the sector [13]. Career choice forms over the course of study, and the two figures describe different stages of it: “considering” is a softer outcome than “intending”. Our self-selected sample may also overrepresent interested students. The size of the undecided group is therefore the more robust finding, and the more useful one for recruitment.

### What deters students

Pay was the strongest barrier, but it did not dominate: preparedness and flexibility were rated almost as high. The same factors recur in medicine, where controllable lifestyle or flexible working, workload and income are among the main determinants of specialty choice [26]. Unlike pay, preparedness and flexibility lie largely within reach of universities and employers. Undergraduate teaching of hospital pharmacy and placements can build preparedness, as the EAHP workforce position paper proposed [3]; placements support the formation of a professional identity [15], and students report feeling better prepared after experiential learning in hospital pharmacy [27]. Exposure alone is not enough, however: in medicine, authentic placements, being treated as part of the team and enthusiastic role models help students test whether a specialty fits them, while a single negative experience can rule it out [28]. Flexibility depends on how hospital pharmacy work is organised, one of the job-quality factors the European Commission names for shortage occupations [19]. Access to hospital placements across Europe is examined in the companion paper **(Horák P, et al**., **unpublished data)**.

### Regional picture

The appeal of hospital pharmacy was shared across Europe, but intention was not. Southeastern Europe had the lowest likelihood and the largest undecided group (44%); Western Europe had the highest consideration and the lowest agreement with six of the barriers. Knowledge does not explain the Southeastern gap: self-rated knowledge there is only slightly lower than in Central and Eastern Europe **(Horák P, et al**., **unpublished data)**, the gap in likelihood hardly changed after adjustment for knowledge, and the knowledge gradient held within regions. Other conditions, such as access to hospital placements, are more likely explanations: in the companion paper, half of the senior students in Southeastern Europe had no access to a hospital placement **(Horák P, et al**., **unpublished data)**. Salary mattered least in Western Europe and most in Eastern and Southeastern Europe, which is consistent with differences in earnings between European countries [29]. Barrier effects were larger between countries than between regions, so national data should guide national action.

### Strengths and limitations

To our knowledge, this is the first multinational European study of students’ orientation towards hospital pharmacy, covering 35 countries, designed jointly by the professional and the student associations. The study plan was written before data collection, deviations and exploratory analyses are identified, effect sizes are reported throughout, and the analysis is reproducible from the raw data; the main conclusions were robust to non-parametric sensitivity analyses.

Several limitations apply. The sample was self-selected through EPSA channels, so students already interested in hospital pharmacy may have been more likely to respond, and whole-sample percentages are upper-bound estimates; a response rate cannot be computed. Czechia and Hungary contributed more than a third of respondents, two regions were excluded from regional comparisons, and 27 countries had too few respondents for country comparisons. The questionnaire was not psychometrically validated, knowledge was self-rated, not tested, and the cross-sectional design shows associations, not causes. The statistical analyses were not preregistered, many tests were run without correction across outcomes, and regional and gender effects were small (η^2^ mostly 0.01–0.05), so we report them as tendencies. Response styles may differ between countries.

### Implications

Pharmacy education should help students know the hospital pharmacist’s role well enough to choose it. Teaching what hospital pharmacists do, high-quality hospital placements and preparation for practice can do this; employers can add flexible working without waiting for pay to change. Longitudinal and intervention studies should test whether such measures turn interest into applications and entry into the workforce.

## Conclusion

Interest in hospital pharmacy among European pharmacy students is considerable but not yet settled: more than half consider the sector, and the undecided outnumber those who reject it two to one. Students are deterred mainly by pay, feeling unprepared and inflexible working rather than by the content of the work, and interest rises steeply with knowledge of the role. Hospital pharmacy appears more unfamiliar than unattractive; the profession’s task is to win over the undecided by showing them what the role involves, preparing them for practice and improving working conditions.

## Supporting information

Supplementary file 1. Questionnaire

Supplementary file 2. CROSS checklist

Supplementary file 3. Country comparisons

Supplementary file 4. Regional, item, gender and year-of-study analyses; software

Supplementary file 5. Countries of study and student mobility

STROBE checklist

## Online supplementary files

1. Questionnaire (also cited by the companion paper).
2. CROSS reporting checklist.
3. Comparison of the eight countries with at least 30 respondents, with <monospace>P1_FigS1_barriers_by_country</monospace>; pairs that depend on the post-hoc procedure marked.
4. Full regional tables with post-hoc tests, including the items with regional effects of η^2^ 0.01–0.03; pairwise comparisons between items; regional models adjusted for knowledge; comparisons by gender and year of study; software used, with versions and references.
5. Countries of study by region, with the source of the regional classification; student mobility.

## Acknowledgements

We thank the past and current EPSA teams for their support of the study, in particular Marina Santiso Serra (EPSA Vice President of External Relations 2024–2025), who coordinated the promotion of the questionnaire through EPSA; the EPSA member associations and the national and local student associations that distributed the questionnaire; and the members of the EAHP Hospital Pharmacy Workforce Expert Panel and the EAHP Board who commented on it.

## Statements

### Contributors

PH conceived the study, designed the methodology, drafted the questionnaire, analysed the data and drafted the manuscript. DKP and DP contributed to the study design and the questionnaire; DP and NW coordinated data collection through EPSA. NM, LMA and CP contributed to the questionnaire and the methodology, and RO’H to the questions on hospital placements. AS contributed to the interpretation of the results. JM supervised the work. All authors critically revised the manuscript for important intellectual content and approved the final version. PH is the guarantor.

### Funding

This work was supported by Charles University (project SVV 260 785). The funder had no role in the design of the study, the collection, analysis or interpretation of the data, the writing of the manuscript or the decision to publish. The EAHP office provided limited administrative support.

### Competing interests

This study is a joint project of EAHP and EPSA and is submitted to EAHP’s journal. NM is EAHP President; RO’H is EAHP Director of Professional Practice and a member of the EAHP Scientific Committee; DKP is EAHP President-elect and was EAHP Vice President at the start of the study; AS was EAHP Immediate Past President during data collection; PH chairs the EAHP workforce project and was an EAHP Board member and EAHP President before the project began, and is Vice President of the Czech Pharmaceutical Society. DP was EPSA President in 2024–2025 and Immediate Past President in 2025–2026, works at Sanofi and was previously an intern at EFPIA; NW was EPSA President in 2025–2026, is EPSA Immediate Past President (2026–2027) and was previously an intern at EFPIA. The authors declare no other competing interests.

### Patient and public involvement

Patients were not involved. Pharmacy students, the study population, were involved through EPSA in the design and distribution of the questionnaire.

### Ethics approval

The Ethics Committee of the University Hospital Motol and 2nd Faculty of Medicine, Charles University in Prague, reviewed the project and decided that formal ethics committee approval was not required because the study did not collect health-related data and was anonymous and non-interventional (reference No. EK-127/25, 16 April 2025). Participation was voluntary and anonymous, and no directly identifying data were collected.

### Data availability statement

Data are available upon reasonable request. A de-identified dataset (without university names, membership of student organisations, free-text answers or exact submission dates; countries of study with fewer than 30 respondents given by region only; country of origin reduced to whether the respondent studies abroad) is available from the corresponding author for non-commercial research. The study plan, the analysis plan and deviations log, and the R scripts used for data preparation, analysis, tables and figures and for building the shared dataset (with package versions in renv.lock) are deposited on OSF (https://doi.org/10.17605/OSF.IO/GB69H).

### Use of artificial intelligence

The authors used Claude (Anthropic) to write the R code for data preparation, statistical analysis, tables and figures and to formulate parts of the manuscript text, and Grammarly to correct the English language. All AI-assisted outputs, including the code and the statistical results, were reviewed and verified by the authors against the underlying data and an earlier analysis of the same data, and edited where necessary. The study design, the choice of statistical methods, the interpretation and the conclusions are the authors’ own, and the authors take full responsibility for the content of this publication.

## Notes

### Author Declarations

The Ethics Committee of the University Hospital Motol and 2nd Faculty of Medicine, Charles University, Prague, Czech Republic waived ethical approval for this work (reference No. EK-127/25, decision of 16 April 2025), because the study was anonymous and non-interventional and did not collect health-related data. Participation was voluntary; the introduction of the questionnaire informed participants about the aim of the study and the research use of their answers, and completing the questionnaire was taken as consent to participate. No directly identifying data were collected.

