## Supplementary file 1. Questionnaire for "Attracting the next generation of hospital pharmacists: a cross-sectional survey of pharmacy students’ career intentions, motivators and barriers in 35 European countries"

In order to submit this form, you should open it with Adobe Acrobat Reader.

EUROPEAN PHARMACEUTICAL STUDENTS' ASSOCIATION · EPSA

eahp european association of hospital pharmacists

### Questionnaire for pharmaceutical students: career choice in relation to hospital pharmacy

This questionnaire aims to understand **factors influencing the choice of a career in hospital pharmacy among pharmaceutical students** in Europe. Your answers are anonymous and will be used for research purposes only. The questionnaire will take you approximately 5-7 minutes to complete. Thank you for your participation!

#### I. Demographic data

##### Your age *

- ○ Less than 20 years old
- ○ 20-22 years old
- ○ 23-25 years
- ○ 26-28 years
- ○ More than 28 years

##### Your gender

- ○ Male
- ○ Female
- ○ Other / Do not wish to specify

##### Country of Study: *

Please Select
[illegible]

Please select the country where your University/School of Pharmacy is located.

##### Country of origin: *

Please Select
[illegible]

Please select country of your origin from the list or select OTHER if you live in a country outside of Europe.

##### Please specify your country of origin

##### University/Faculty of Pharmacy:

**Year of study: ***

Please specify the name of your University/Faculty of Pharmacy, preferably in English

Please Select
[illegible]

**Are you a member of a local pharmaceutical student organisation?**

○ Yes
○ No

#### II. Key drivers of career choice

**What are the most CRITICAL FACTORS THAT DRIVE YOUR FUTURE CAREER CHOICE? Please rate on a scale of 1 (not at all important) to 5 (very important).**

| | 1 | 2 | 3 | 4 | 5 |
|---|---|---|---|---|---|
| PERSONAL INTERESTS AND PASSIONS: (towards specific pharmacy sectors, such as community pharmacy, industrial pharmacy, hospital pharmacy, academia, and science…) | ○ | ○ | ○ | ○ | ○ |
| SKILLS AND ABILITIES: I prefer a career choice in the sector where I feel confident in my capabilities and where my strengths can be utilised. | ○ | ○ | ○ | ○ | ○ |
| JOB MARKET DEMAND: I prefer a career in fields with high demand and good job prospects. | ○ | ○ | ○ | ○ | ○ |
| ECONOMIC FACTORS: Potential earnings and job stability. | ○ | ○ | ○ | ○ | ○ |
| EDUCATIONAL OPPORTUNITIES: I prefer a career with accessible and reputable educational pathways and a workplace that gives me an opportunity to pursue further studies (post-graduate degrees) | ○ | ○ | ○ | ○ | ○ |
| INFLUENCE OF FAMILY AND PEERS. Family expectations and peer influence. | ○ | ○ | ○ | ○ | ○ |
| WORK-LIFE BALANCE. | ○ | ○ | ○ | ○ | ○ |
| SOCIAL IMPACT AND VALUES. I prefer a career that aligns with my values. I prefer a career where I can contribute to society in meaningful ways. | ○ | ○ | ○ | ○ | ○ |
| CAREER ADVANCEMENT OPPORTUNITIES. The potential for growth and advancement in a career is an important factor. | ○ | ○ | ○ | ○ | ○ |
| WORKING CONDITIONS. The nature of the work environment, including factors like job strain, safety, and overall working conditions. | ○ | ○ | ○ | ○ | ○ |

### III. Interest in hospital pharmacy

**Are you considering a career in hospital pharmacy after graduation?** *

- ○ Yes, definitely
- ○ Rather yes
- ○ Not sure
- ○ Rather not
- ○ Definitely not

**What is the likelihood that you would choose hospital pharmacy as your future career? [1 = very unlikely, 10 = very likely]** *

| | 1 | 2 | 3 | 4 | 5 | 6 | 7 | 8 | 9 | 10 | |
| --- | --- | --- | --- | --- | --- | --- | --- | --- | --- | --- | --- |
| Very unlikely | ○ | ○ | ○ | ○ | ○ | ○ | ○ | ○ | ○ | ○ | Very likely |

### IV. Awareness of hospital pharmacy

**How would you rate your knowledge of the role of a hospital pharmacist?** *

- ○ Very good
- ○ Good
- ○ Average
- ○ Low
- ○ None

**Are you getting enough information about hospital pharmacy during your studies?** *

- ○ Yes, definitely
- ○ Rather yes
- ○ Don't know
- ○ Rather not
- ○ Definitely not

**From what sources do you get your information about hospital pharmacy? (select all that apply)** *

- ☐ University lectures and seminars; information from lecturers
- ☐ Internships and placements in the hospital
- ☐ Workshops and conferences
- ☐ Internet and social networks
- ☐ From classmates and friends
- ☐ Other

### V. Attractive aspects of hospital pharmacy

**How would you rate the overall attractiveness of hospital pharmacy as a career path? [Scale 1-10, where 1 = not attractive at all, 10 = very attractive]**

| | 1 | 2 | 3 | 4 | 5 | 6 | 7 | 8 | 9 | 10 | |
|---|---|---|---|---|---|---|---|---|---|---|---|
| Not attractive at all | ○ | ○ | ○ | ○ | ○ | ○ | ○ | ○ | ○ | ○ | Very attractive |

**How important are the following aspects to you when considering a career in hospital pharmacy? Please rate on a scale of 1 (not at all important) to 5 (very important).**

| | 1 | 2 | 3 | 4 | 5 |
|---|---|---|---|---|---|
| **Diverse work activities within the hospital pharmacy** | ○ | ○ | ○ | ○ | ○ |
| **Opportunity to work directly with other healthcare professionals and multi-professional teams** | ○ | ○ | ○ | ○ | ○ |
| **Access to modern technology and pharmaceuticals** | ○ | ○ | ○ | ○ | ○ |
| **Professional growth, the opportunity to specialise and further education** | ○ | ○ | ○ | ○ | ○ |
| **Job stability** | ○ | ○ | ○ | ○ | ○ |
| **Opportunity to influence patient care** | ○ | ○ | ○ | ○ | ○ |
| **Salary** | ○ | ○ | ○ | ○ | ○ |
| **Work environment in the hospital** | ○ | ○ | ○ | ○ | ○ |

#### VI. Disincentives to a career in hospital pharmacy

**To what extent do you agree with the following statements? Please rate on a scale of 1 (strongly disagree) to 5 (strongly agree).**

| | 1 | 2 | 3 | 4 | 5 |
|---|---|---|---|---|---|
| **I do not have enough information about what the job of a hospital pharmacist entails.** | ○ | ○ | ○ | ○ | ○ |
| **I feel inadequately prepared for the practical demands of hospital pharmacy.** | ○ | ○ | ○ | ○ | ○ |
| **The residency programme/specialisation programme is too demanding and/or too difficult to enroll in.** | ○ | ○ | ○ | ○ | ○ |
| **I do not see a clear career pathway/progression path in the hospital pharmacy sector.** | ○ | ○ | ○ | ○ | ○ |
| **I do not see access to the patient and clinical activities of a hospital pharmacist.** | ○ | ○ | ○ | ○ | ○ |
| **Working in a hospital is too stressful.** | ○ | ○ | ○ | ○ | ○ |
| **The pay in hospital pharmacies is inadequate.** | ○ | ○ | ○ | ○ | ○ |
| **I prefer to work in other pharmacy sectors (community pharmacy, industry and others).** | ○ | ○ | ○ | ○ | ○ |

| | | | | | |
| --- | --- | --- | --- | --- | --- |
| **Hospital pharmacy offers fewer opportunities for professional growth.** | ○ | ○ | ○ | ○ | ○ |
| **Hospital work is not flexible enough (working hours, shifts, less opportunity for remote working).** | ○ | ○ | ○ | ○ | ○ |

### Questions for students in 3/4/5/6th year and graduates

**Did you (or will you) encounter any opportunities for internship or placement in hospital pharmacy during your studies? ***

- ○ Yes, it is a mandatory part of our curricula
- ○ Yes, I did/will do an internship/externship, even if it was not mandatory
- ○ Yes, but I did not take advantage of this opportunity
- ○ No, the opportunity was not offered
- ○ No, I don't know if there is/was such an opportunity

**Would more information or experience in hospital pharmacy during your studies have increased your interest in this career? ***

- ○ Yes, definitely
- ○ Rather yes
- ○ Don't know
- ○ Rather not
- ○ Definitely not

**If you already finished your hospital internship/placement, how did it change your view of the overall attractiveness of hospital pharmacy as a career? ***

- ○ I now have a more POSITIVE view of the overall attractiveness of hospital pharmacy as a career.
- ○ I now have a more NEGATIVE view of the overall attractiveness of hospital pharmacy as a career.
- ○ The hospital internship/placement has not changed my view of the overall attractiveness of hospital pharmacy as a career.
- ○ I have not yet finished my hospital internship/placement.

### End

**Do you have any suggestions on how hospital pharmacy could be more widely promoted to pharmaceutical students?**

You can reply in your own language if you wish.

**Do you have any other comments?**

You can reply in your own language if you wish.
