## Supplementary file 2. CROSS checklist for "Attracting the next generation of hospital pharmacists: a cross-sectional survey of pharmacy students’ career intentions, motivators and barriers in 35 European countries"

### Online supplementary file 2. CROSS reporting checklist

Attracting the next generation of hospital pharmacists: a cross-sectional survey of pharmacy students’ career intentions, motivators and barriers in 35 European countries. Checklist: Consensus-Based Checklist for Reporting of Survey Studies (CROSS; Sharma A, et al. J Gen Intern Med 2021;36:3179–87, doi:10.1007/s11606-021-06737-1). Item descriptions are abbreviated; the full wording is in the original checklist. Locations refer to the manuscript sections.

| Item | Checklist item (abbreviated) | Reported in | How it is addressed |
| --- | --- | --- | --- |
| **Title and abstract** | | | |
| 1a | Design named ("survey" plus a common design term) in title or abstract | Title; Abstract (Methods) | Title: "…a cross-sectional survey of pharmacy students’ career intentions, motivators and barriers in 35 European countries"; abstract: "Cross-sectional online survey…". |
| 1b | Informative structured abstract | Abstract | Structured abstract: Objectives, Methods, Results, Conclusions (EJHP format). |
| **Introduction** | | | |
| 2 | Background and rationale; why the survey is needed | Introduction, paragraphs 1–3 | Workforce as the constraint on hospital pharmacy; profession attributes weak recruitment to low awareness; no multinational European student data. |
| 3 | Specific aims or objectives | Introduction, last paragraph | Proportion considering hospital pharmacy; motivators specific to hospital pharmacy; barriers; association with self-rated knowledge; regional differences. |
| **Methods** | | | |
| 4 | Study design named in Methods | Methods – Design and setting | "cross-sectional, multinational online survey"; reported following CROSS. |
| 5a | Description of the questionnaire (sections, questions) | Methods – Questionnaire; Supplementary file 1 | Items used in this paper are listed; the full questionnaire (six thematic sections, a section on hospital placements and two optional open questions) is in Supplementary file 1. |
| 5b | Instruments used, scoring, validity and reliability | Methods – Questionnaire; Discussion – Strengths and limitations | No previously validated instrument was used; items were developed by the study team (career drivers derived from COM(2024) 131 and the literature); scales and scoring are described; "Its items were developed for this study and not psychometrically validated." Also stated as a limitation. Items are analysed one by one, not summed into scales, so reliability coefficients (e.g. Cronbach’s alpha) do not apply; content validity rests on development by the international expert panel and pretesting (5c). |
| 5c | Pretesting (method, number, participants) | Methods – Questionnaire | Online form tested by representatives of EPSA and EAHP in January 2025; their feedback was incorporated; no pilot with students. |
| 5d | Questionnaire provided | Supplementary file 1 | Full questionnaire as Supplementary file 1. |
| 6a | Study population, location, eligibility and exclusion criteria | Methods – Participants and recruitment; Grouping variables | Pharmacy students at European universities and pharmacists within 2 years of graduation; test submission removed; one repeated submission removed (only the earlier record kept); Northern and Southwestern Europe excluded from regional comparisons; countries with fewer than 30 respondents excluded from country comparisons. Eligibility by country of study, chosen from a closed list of 49 European countries (Albania, Andorra, Armenia, Austria, Azerbaijan, Belarus, Belgium, Bosnia and Herzegovina, Bulgaria, Croatia, Cyprus, Czechia, Denmark, Estonia, Finland, France, Germany, Georgia, Greece, Hungary, Iceland, Ireland, Italy, Latvia, Liechtenstein, Lithuania, Luxembourg, Malta, Moldova, Monaco, Montenegro, Netherlands, North Macedonia, Norway, Poland, Portugal, Romania, Russia, San Marino, Serbia, Slovakia, Slovenia, Spain, Sweden, Switzerland, Turkey, Ukraine, United Kingdom, Vatican City); respondents came from 35 of them. Nationality not restricted (country of origin had an "Other" option). |
| 6b | Sampling technique | Methods – Participants and | Self-selected convenience sample through EPSA member associations, communication |

| Item | Checklist item (abbreviated) | Reported in | How it is addressed |
|---|---|---|---|
| | | recruitment | channels and events. |
| 6c | Sample size and its calculation | Methods – Participants and recruitment | No sample size was calculated in advance; all valid responses received during the survey period were analysed. |
| 6d | Representativeness of the sample | Discussion – Strengths and limitations | Self-selected sample; whole-sample percentages are upper-bound estimates; Czechia and Hungary contributed more than a third of respondents; 27 countries too small for comparison. |
| 7a | Mode of administration and contacts | Methods – Questionnaire; Participants and recruitment | Online, in English, on the Jotform platform; distributed through EPSA member associations, EPSA communication channels and events, with support from national and local student associations. |
| 7b | Time frame | Methods – Participants and recruitment | 21 April 2025 to 8 January 2026. |
| 7c | Entry process; prevention of multiple participation (web surveys) | Methods – Participants and recruitment | Submissions were not restricted by IP address or device, so that students sharing a university network could take part. Data were entered by respondents directly into the online form (no manual data entry). The records were checked for duplicates; one pair identical in every answer was treated as a repeated submission and only the earlier record was kept. |
| 8 | Preparation before the survey (training, advertising) | Methods – Questionnaire; Participants and recruitment | Testing of the online form; promotion through EPSA and local student organisations. |
| 9a | Ethical approval and consent | Methods – Ethics and patient and public involvement; Statements – Ethics approval | Ethics Committee of the University Hospital Motol and 2nd Faculty of Medicine, Charles University: formal approval not required (EK-127/25, 16 April 2025); participation voluntary and anonymous; no directly identifying data collected; consent implied by submission of the questionnaire. |
| 9b | Anonymity, confidentiality, protection from unauthorised access | Methods – Ethics and patient and public involvement; Data availability statement | Anonymous; no directly identifying data collected; responses stored on Jotform's EU servers (eu.jotform.com, Frankfurt, Germany) in an account protected by two-factor authentication, accessible to the investigators only; shared dataset de-identified. IP addresses recorded automatically by Jotform were not exported or analysed. |
| 10a | Statistical methods and software | Methods – Statistical analysis; Supplementary file 4 (Table S4.23) | Welch t-test and Welch ANOVA with Games–Howell; Kruskal–Wallis and Mann–Whitney with Dunn–Bonferroni; repeated-measures ANOVA with Holm-adjusted paired t-tests; Spearman correlation; HC3 linear models; R 4.6.1; packages with versions and references in Supplementary file 4 (Table S4.23). |
| 10b | Modification of variables | Methods – Grouping variables; Statistical analysis; Supplementary file 5 (Table S5.1) | Regions (classification formerly used by the CIA World Factbook; Cyprus and Georgia assigned by the authors; all countries of study by region in Table S5.1); countries with $n \geq 30$; rating scales treated as quasi-interval; "Not sure" and "Don't know" excluded from ordinal tests. |
| 10c | Handling of missing data | Methods – Statistical analysis; Table 2 | Missing answers were not imputed; each analysis used all respondents who answered the items concerned, and the repeated-measures analyses used respondents who answered every item of a block. Item non-response was low (Table 2: $n$ = 869–883 per item; motivators complete for 858). |
| 10d | Non-response error | Discussion – Strengths and limitations | No response rate can be computed for an open link; addressed only as a limitation. |
| 10e | Loss to follow-up (longitudinal surveys) | — | Cross-sectional survey. |

| Item | Checklist item (abbreviated) | Reported in | How it is addressed |
| --- | --- | --- | --- |
| 10f | Weighting or other adjustment for non-representativeness | Methods – Statistical analysis | No weighting was applied. |
| 10g | Sensitivity analyses | Methods – Statistical analysis | Kruskal–Wallis for every parametric comparison; Mann–Whitney for gender; Dwass–Steel–Critchlow–Fligner for pairwise comparisons; Wilcoxon signed-rank for item pairs. |
| **Results** | | | |
| 11a | Numbers at each stage (flow diagram if possible) | Methods – Participants and recruitment; Results – Sample; Table 1; Table 3; Supplementary file 3 (Table S3.1) | Exclusions stated in Methods (test record; one repeated submission); 883 analysed (Results – Sample); 870 in the regional comparisons (group sizes in the header of Table 3); 669 in the country comparisons (Table S3.1). |
| 11b | Reasons for non-participation | — | Not available for an open survey link. |
| 11c | Response rate and its definition | Discussion – Strengths and limitations | Cannot be computed (unknown number of students reached); stated as a limitation. |
| 11d | Unique visitors, view and completion proportions (web surveys) | — | Not available: the survey platform stored only submitted questionnaires, so form views and incomplete responses were not recorded. |
| 12 | Characteristics of participants | Results – Sample; Table 1; Supplementary files 3 and 5 | Gender, age, year of study, membership, region and country of study, study abroad; respondents in the country comparisons (Table S3.1); all countries of study by region (Table S5.1); the 128 respondents studying abroad by country of origin and country of study (Tables S5.2–S5.3). |
| 13a | Unadjusted (and adjusted) estimates with 95% CI and p values | Results; Tables 2–3; Figure 3; Supplementary files 3 and 4 | Means with 95% CI, test statistics, p values and effect sizes; country comparisons with post-hoc pairs in Supplementary file 3; regional estimates adjusted for self-rated knowledge in Supplementary file 4. |
| 13b | Model building, fit and assumptions for multivariable analyses | Methods – Statistical analysis; Supplementary file 4 | Linear models of likelihood and attractiveness on region and knowledge with HC3 standard errors (exploratory); model details in Supplementary file 4. |
| 13c | Sensitivity analysis results | Results – Interest in a hospital pharmacy career; Regional differences in motivators and barriers; Supplementary files 3 and 4 | Dwass–Steel–Critchlow–Fligner identified the same regional pairs; Kruskal–Wallis changed the conclusion for 6 of 56 comparisons (five by country, one by region), none concerning a barrier, likelihood or attractiveness. In Supplementary file 3 the items and pairs whose conclusion depends on the test or the post-hoc procedure are marked (†). Wilcoxon tests for the item pairs in Supplementary file 4. No imputation, so no complete-case comparison. |
| **Discussion** | | | |
| 14 | Limitations and sources of bias | Discussion – Strengths and limitations | Self-selection, unknown response rate, country imbalance, excluded regions, self-rated knowledge, cross-sectional design, no preregistration, multiplicity, response styles. |
| 15 | Cautious interpretation; areas for future research | Discussion – Unknown rather than unattractive; Strengths and limitations; Implications | Causal direction between knowledge and interest discussed; regional and gender effects reported as tendencies; longitudinal and intervention studies proposed to test whether the suggested measures turn interest into applications and entry into the workforce. |
| 16 | Generalisability (external validity) | Discussion – Strengths and limitations; Regional picture | Upper-bound percentages; regional means hide country differences; national data should guide national action. |
| **Other sections** | | | |
| 17 | Role of the funding source | Statements – Funding | Funding statement: "This work was supported by Charles University (project SVV 260 785). The funder had no role in the design of the study, the collection, analysis or interpretation of the data, the writing of the manuscript or the decision to publish. The |

| Item | Checklist item (abbreviated) | Reported in | How it is addressed |
| --- | --- | --- | --- |
| | | | EAHP office provided limited administrative support." |
| 18 | Conflicts of interest | Statements – Competing interests | Competing interests statement: the study is an EAHP–EPSA project submitted to EAHP's journal; the authors' roles in EAHP and EPSA are declared. |
| 19 | Acknowledgements with contributions | Statements – Acknowledgements | Marina Santiso Serra (EPSA) named with her contribution; current and past EPSA teams; EPSA member associations and national and local student associations; EAHP Hospital Pharmacy Workforce Expert Panel and Board. |
