## Supplementary file 3. Country comparisons for "Attracting the next generation of hospital pharmacists: a cross-sectional survey of pharmacy students’ career intentions, motivators and barriers in 35 European countries"

### Supplementary file 3. Comparison of the eight countries of study with at least 30 respondents

**Table S3.1**
*Respondents in the Country Comparisons*

| Country | Region | $n$ | % |
|---|---|---|---|
| Czechia | Central Europe | 184 | 28 |
| Hungary | Central Europe | 153 | 23 |
| Italy | Southern Europe | 108 | 16 |
| United Kingdom | Western Europe | 72 | 11 |
| Bosnia and Herzegovina | Southeastern Europe | 42 | 6 |
| Latvia | Eastern Europe | 39 | 6 |
| Slovenia | Central Europe | 38 | 6 |
| Slovakia | Central Europe | 33 | 5 |

*Note.* Countries of study with at least 30 respondents (8 countries; 669 of 883 respondents). Percentages of the respondents in the country comparisons. Country of study, not country of origin.

**Table S3.2**
*Importance of Career-Choice Drivers by Country of Study*

| | M (SD) | | | | | | | | Welch ANOVA | | | | | |
|---|---|---|---|---|---|---|---|---|---|---|---|---|---|---|
| Item | Czechia | Hungary | Italy | United Kingdom | Bosnia and Herzegovina | Latvia | Slovenia | Slovakia | $F$ | $df2$ | $p$ | $\eta^2$ | $p$ *(K–W)* | |
| Personal interests and passions | 4.40 (0.82) | 4.46 (0.75) | 4.56 (0.81) | 4.54 (0.87) | 4.33 (1.03) | 4.33 (0.81) | 4.74 (0.45) | 4.33 (0.92) | 2.56 | 175.33 | .016 | 0.015 | .084 | † |
| Skills and abilities | 4.26 (0.89) | 4.52 (0.66) | 4.21 (0.88) | 4.49 (0.79) | 4.55 (0.86) | 4.15 (0.78) | 4.26 (0.79) | 4.30 (0.81) | 2.94 | 171.85 | .006 | 0.028 | .002 | |
| Job market demand | 3.93 (0.92) | 4.01 (0.95) | 4.10 (0.90) | 4.10 (0.95) | 4.10 (0.98) | 4.36 (0.87) | 3.55 (0.92) | 3.91 (1.01) | 2.68 | 172.20 | .012 | 0.027 | .003 | |
| Economic factors | 4.35 (0.82) | 4.36 (0.80) | 4.32 (0.78) | 4.33 (0.93) | 4.31 (1.00) | 4.54 (0.79) | 4.05 (0.77) | 4.45 (0.79) | 1.21 | 172.12 | .300 | 0.011 | .098 | |
| Educational opportunities | 3.54 (1.14) | 3.90 (0.98) | 3.90 (1.03) | 3.88 (1.05) | 3.88 (1.25) | 4.05 (0.83) | 3.61 (1.13) | 3.73 (1.23) | 2.39 | 172.54 | .023 | 0.024 | .034 | |
| Influence of family and peers | 2.39 (1.24) | 2.86 (1.38) | 2.26 (1.31) | 2.71 (1.19) | 2.40 (1.29) | 2.33 (1.22) | 2.24 (1.28) | 2.36 (1.22) | 2.86 | 173.39 | .008 | 0.032 | .002 | |
| Work–life balance | 4.07 (0.94) | 4.32 (0.98) | 4.18 (0.93) | 4.38 (0.85) | 4.26 (1.08) | 4.10 (0.91) | 4.45 (0.55) | 4.21 (0.89) | 2.24 | 176.65 | .033 | 0.018 | .025 | |
| Social impact and values | 3.96 (1.02) | 4.06 (1.00) | 4.13 (1.03) | 4.38 (0.72) | 4.21 (1.05) | 3.97 (0.90) | 4.00 (0.93) | 4.06 (0.86) | 2.27 | 174.72 | .031 | 0.017 | .085 | † |
| Career advancement opportunities | 3.99 (0.98) | 4.16 (0.83) | 4.22 (0.93) | 4.32 (0.99) | 4.26 (1.04) | 4.21 (0.83) | 3.82 (0.77) | 4.15 (0.97) | 2.11 | 173.17 | .045 | 0.021 | .003 | |
| Working conditions | 4.24 (0.92) | 4.38 (0.79) | 4.44 (0.83) | 4.44 (0.84) | 4.50 (0.86) | 4.05 (0.86) | 4.37 (0.75) | 4.52 (0.62) | 1.79 | 175.57 | .091 | 0.019 | .033 | † |

*Note.* Group sizes: Czechia $n = 184$; Hungary $n = 153$; Italy $n = 108$; United Kingdom $n = 72$; Bosnia and Herzegovina $n = 42$; Latvia $n = 39$; Slovenia $n = 38$; Slovakia $n = 33$. Welch's one-way ANOVA with $df1 = 7$; $\eta^2$ from the standard sum-of-squares decomposition. $p$ (K–W) = Kruskal–Wallis test as a sensitivity analysis. † the two tests lead to different conclusions at $p < .05$ (3 items).

**Table S3.3**
*Importance of Career-Choice Drivers by Country of Study: Post-Hoc Comparisons*

| Item | Higher mean | Lower mean | Mean difference | 95% CI | $p$ |
| --- | --- | --- | --- | --- | --- |
| Personal interests and passions | Slovenia | Czechia | 0.33 | [0.04, 0.63] | .013 |
| Skills and abilities | no significant pairwise difference | | | | |
| Job market demand | Latvia | Slovenia | 0.81 | [0.17, 1.44] | .004 |
| | Italy | Slovenia | 0.55 | [0.01, 1.09] | .044 |
| Educational opportunities | Latvia | Czechia | 0.51 | [0.02, 1.00] | .036 |
| Influence of family and peers | Hungary | Italy | 0.60 | [0.08, 1.11] | .011 |
| | Hungary | Czechia | 0.47 | [0.03, 0.91] | .027 |
| Work–life balance | Slovenia | Czechia | 0.38 | [0.03, 0.73] | .024 |
| Social impact and values | United Kingdom | Czechia | 0.42 | [0.07, 0.77] | .007 |
| Career advancement opportunities | no significant pairwise difference | | | | |

*Note.* Games–Howell comparisons following a significant Welch ANOVA; only pairs with $p < .05$ are listed.

**Table S3.4**
*Importance of Motivators Specific to Hospital Pharmacy by Country of Study*

| | M (SD) | | | | | | | | Welch ANOVA | | | | | |
|---|---|---|---|---|---|---|---|---|---|---|---|---|---|---|
| Item | Czechia | Hungary | Italy | United Kingdom | Bosnia and Herzegovina | Latvia | Slovenia | Slovakia | $F$ | $df2$ | $p$ | $\eta^2$ | $p$ *(K–W)* | |
| Diverse work activities within the hospital pharmacy | 4.06 (0.90) | 4.12 (0.88) | 4.22 (0.82) | 4.18 (0.89) | 4.02 (0.98) | 4.08 (0.77) | 4.35 (0.59) | 4.00 (0.98) | 1.24 | 172.56 | .284 | 0.010 | .641 | |
| Opportunity to work directly with other healthcare professionals and multi-professional teams | 3.99 (1.08) | 4.26 (0.97) | 4.39 (0.85) | 4.25 (0.88) | 4.17 (0.96) | 4.33 (0.81) | 4.30 (0.88) | 4.03 (1.06) | 2.06 | 171.73 | .050 | 0.023 | .061 | † |
| Access to modern technology and pharmaceuticals | 4.02 (1.00) | 4.34 (0.82) | 4.33 (0.87) | 3.90 (0.95) | 4.36 (0.93) | 4.56 (0.68) | 3.84 (1.04) | 4.28 (0.68) | 5.11 | 172.89 | < .001 | 0.051 | < .001 | |
| Professional growth, the opportunity to specialise and further education | 4.16 (0.94) | 4.32 (0.89) | 4.44 (0.82) | 4.53 (0.82) | 4.45 (0.89) | 4.62 (0.67) | 4.27 (0.84) | 4.38 (0.79) | 2.68 | 172.84 | .012 | 0.027 | .004 | |
| Job stability | 4.31 (0.82) | 4.46 (0.83) | 4.49 (0.71) | 4.54 (0.71) | 4.57 (0.91) | 4.62 (0.54) | 4.35 (0.75) | 4.56 (0.76) | 1.76 | 172.72 | .097 | 0.017 | .037 | † |
| Opportunity to influence patient care | 4.19 (0.93) | 4.11 (1.07) | 4.41 (0.87) | 4.55 (0.77) | 4.31 (1.09) | 4.33 (0.74) | 4.19 (0.78) | 4.22 (1.13) | 2.39 | 171.50 | .023 | 0.022 | .015 | |
| Salary | 4.09 (0.99) | 4.19 (0.98) | 4.25 (0.88) | 4.14 (1.03) | 4.31 (1.07) | 4.51 (0.72) | 4.03 (1.01) | 4.16 (1.02) | 1.63 | 170.96 | .129 | 0.013 | .197 | |
| Work environment in the hospital | 3.98 (1.09) | 4.14 (1.11) | 4.17 (0.96) | 4.43 (0.78) | 4.24 (1.12) | 4.23 (0.99) | 4.16 (0.83) | 4.00 (1.11) | 2.01 | 171.73 | .056 | 0.017 | .121 | |

*Note.* Group sizes: Czechia $n$ = 180–183; Hungary $n$ = 148–149; Italy $n$ = 104–106; United Kingdom $n$ = 71–72; Bosnia and Herzegovina $n$ = 42; Latvia $n$ = 39; Slovenia $n$ = 37; Slovakia $n$ = 32. Welch's one-way ANOVA with $df1 = 7$; $\eta^2$ from the standard sum-of-squares decomposition. $p$ (K–W) = Kruskal–Wallis test as a sensitivity analysis. † the two tests lead to different conclusions at $p < .05$ (2 items).

**Table S3.5**
*Importance of Motivators Specific to Hospital Pharmacy by Country of Study: Post-Hoc Comparisons*

| Item | Higher mean | Lower mean | Mean difference | 95% CI | $p$ |
|---|---|---|---|---|---|
| Opportunity to work directly with other healthcare professionals and multi-professional teams | Italy | Czechia | 0.40 | [0.05, 0.75] | .015 |
| Access to modern technology and pharmaceuticals | Latvia | United Kingdom | 0.66 | [0.18, 1.15] | .001 |
| | Latvia | Czechia | 0.55 | [0.14, 0.96] | .002 |
| | Latvia | Slovenia | 0.73 | [0.09, 1.36] | .015 |
| | Hungary | United Kingdom | 0.44 | [0.04, 0.84] | .022 |
| | Hungary | Czechia | 0.33 | [0.02, 0.63] | .027 |
| Professional growth, the opportunity to specialise and further education | Latvia | Czechia | 0.46 | [0.06, 0.86] | .014 |
| | United Kingdom | Czechia | 0.37 | [0.00, 0.74] | .047 |
| Opportunity to influence patient care | United Kingdom | Hungary | 0.44 | [0.05, 0.83] | .014 |
| | United Kingdom | Czechia | 0.35 | [0.00, 0.71] | .047 |

*Note.* Games–Howell comparisons following a significant Welch ANOVA; only pairs with $p < .05$ are listed.

**Table S3.6**
*Agreement With Disincentive Statements by Country of Study*

| | M (SD) | | | | | | | | Welch ANOVA | | | | |
|---|---|---|---|---|---|---|---|---|---|---|---|---|---|
| Item | Czechia | Hungary | Italy | United Kingdom | Bosnia and Herzegovina | Latvia | Slovenia | Slovakia | $F$ | $df2$ | $p$ | $\eta^2$ | $p$ *(K–W)* |
| I do not have enough information about what the job of a hospital pharmacist entails. | 2.78 (1.20) | 3.38 (1.20) | 3.21 (1.36) | 2.68 (1.21) | 3.79 (1.00) | 3.21 (1.13) | 3.50 (0.98) | 3.06 (1.37) | 7.88 | 174.69 | < .001 | 0.069 | < .001 |
| I feel inadequately prepared for the practical demands of hospital pharmacy. | 3.14 (1.18) | 3.35 (1.08) | 3.14 (1.11) | 2.68 (1.17) | 3.71 (1.24) | 3.51 (1.10) | 3.50 (0.86) | 3.36 (1.17) | 4.56 | 173.85 | < .001 | 0.048 | < .001 |
| The residency programme/specialisation programme is too demanding and/or too difficult to enroll in. | 2.75 (0.96) | 3.10 (0.99) | 3.37 (1.19) | 2.68 (0.90) | 3.33 (1.24) | 2.72 (0.79) | 2.92 (1.15) | 2.58 (0.83) | 6.20 | 173.72 | < .001 | 0.066 | < .001 |
| I do not see a clear career pathway/progression path in the hospital pharmacy sector. | 2.48 (1.09) | 2.95 (1.19) | 2.54 (1.26) | 2.06 (0.89) | 2.64 (1.14) | 3.49 (1.00) | 2.89 (1.09) | 2.67 (1.24) | 10.63 | 173.48 | < .001 | 0.082 | < .001 |
| I do not see access to the patient and clinical activities of a hospital pharmacist. | 2.43 (1.11) | 2.95 (1.17) | 2.62 (1.15) | 2.00 (0.95) | 2.81 (1.21) | 3.18 (0.97) | 2.61 (1.00) | 2.52 (1.09) | 8.69 | 174.25 | < .001 | 0.074 | < .001 |
| Working in a hospital is too stressful. | 3.18 (1.12) | 3.32 (1.09) | 2.75 (1.20) | 2.60 (1.00) | 3.52 (1.23) | 3.00 (1.12) | 2.74 (1.06) | 3.30 (1.05) | 6.28 | 173.00 | < .001 | 0.062 | < .001 |
| The pay in hospital pharmacies is inadequate. | 3.63 (1.08) | 3.02 (0.94) | 2.89 (1.15) | 3.33 (1.06) | 3.31 (1.14) | 3.72 (1.02) | 3.66 (0.97) | 3.58 (1.00) | 8.20 | 172.71 | < .001 | 0.081 | < .001 |
| I prefer to work in other pharmacy sectors (community pharmacy, industry and others). | 3.02 (1.30) | 3.33 (1.26) | 2.70 (1.33) | 2.82 (1.21) | 3.26 (1.27) | 3.36 (1.11) | 2.89 (1.43) | 3.09 (1.26) | 3.07 | 173.23 | .004 | 0.032 | .004 |
| Hospital pharmacy offers fewer opportunities for professional growth. | 2.62 (1.16) | 2.73 (1.14) | 2.71 (1.37) | 2.14 (1.13) | 3.17 (1.03) | 3.28 (0.97) | 2.68 (1.09) | 2.79 (1.22) | 5.79 | 174.46 | < .001 | 0.049 | < .001 |
| Hospital work is not flexible enough (working hours, shifts, less opportunity for remote working). | 3.36 (1.10) | 3.21 (1.04) | 2.82 (1.17) | 3.04 (1.13) | 3.48 (1.21) | 3.44 (1.27) | 3.29 (0.90) | 3.48 (1.33) | 3.01 | 171.67 | .005 | 0.035 | .002 |

*Note.* Group sizes: Czechia $n = 184$; Hungary $n = 153$; Italy $n = 108$; United Kingdom $n = 72$; Bosnia and Herzegovina $n = 42$; Latvia $n = 39$; Slovenia $n = 38$; Slovakia $n = 33$. Welch's one-way ANOVA with $df1 = 7$; $\eta^2$ from the standard sum-of-squares decomposition. $p$ (K–W) = Kruskal–Wallis test as a sensitivity analysis. The two tests lead to the same conclusion for every item.

**Table S3.7**
*Agreement With Disincentive Statements by Country of Study: Post-Hoc Comparisons*

| Item | Higher mean | Lower mean | Mean difference | 95% CI | $p$ |
|---|---|---|---|---|---|
| I do not have enough information about what the job of a hospital pharmacist entails. | Bosnia and Herzegovina | Czechia | 1.01 | [0.45, 1.56] | < .001 |
| | Bosnia and Herzegovina | United Kingdom | 1.11 | [0.45, 1.76] | < .001 |
| | Hungary | Czechia | 0.60 | [0.20, 1.00] | < .001 |
| | Hungary | United Kingdom | 0.70 | [0.17, 1.23] | .002 |
| | Slovenia | Czechia | 0.72 | [0.15, 1.29] | .004 |
| | Slovenia | United Kingdom | 0.82 | [0.16, 1.48] | .005 |
| I feel inadequately prepared for the practical demands of hospital pharmacy. | Bosnia and Herzegovina | United Kingdom | 1.03 | [0.30, 1.77] | < .001 |
| | Slovenia | United Kingdom | 0.82 | [0.21, 1.43] | .002 |
| | Hungary | United Kingdom | 0.67 | [0.16, 1.17] | .002 |
| | Latvia | United Kingdom | 0.83 | [0.14, 1.53] | .008 |
| The residency programme/specialisation programme is too demanding and/or too difficult to enroll in. | Italy | Czechia | 0.62 | [0.21, 1.03] | < .001 |
| | Italy | United Kingdom | 0.69 | [0.21, 1.17] | < .001 |
| | Italy | Slovakia | 0.79 | [0.22, 1.37] | .001 |
| | Italy | Latvia | 0.65 | [0.12, 1.18] | .006 |
| | Hungary | Czechia | 0.35 | [0.03, 0.68] | .022 |
| | Hungary | United Kingdom | 0.42 | [0.02, 0.83] | .036 |
| | Hungary | Slovakia | 0.53 | [0.01, 1.05] | .044 |
| | Bosnia and Herzegovina | Slovakia | 0.76 | [0.01, 1.51] | .046 |
| I do not see a clear career | Latvia | United Kingdom | 1.43 | [0.84, 2.03] | < .001 |

| Item | Higher mean | Lower mean | Mean difference | 95% CI | $p$ |
|---|---|---|---|---|---|
| pathway/progression path in the hospital pharmacy sector. | | | | | |
| | Hungary | United Kingdom | 0.89 | [0.46, 1.33] | < .001 |
| | Latvia | Czechia | 1.00 | [0.44, 1.57] | < .001 |
| | Latvia | Italy | 0.95 | [0.33, 1.57] | < .001 |
| | Slovenia | United Kingdom | 0.84 | [0.20, 1.48] | .003 |
| | Hungary | Czechia | 0.46 | [0.08, 0.85] | .006 |
| | Latvia | Bosnia and Herzegovina | 0.84 | [0.10, 1.59] | .014 |
| | Czechia | United Kingdom | 0.43 | [0.02, 0.83] | .030 |
| I do not see access to the patient and clinical activities of a hospital pharmacist. | Hungary | United Kingdom | 0.95 | [0.50, 1.40] | < .001 |
| | Latvia | United Kingdom | 1.18 | [0.58, 1.78] | < .001 |
| | Hungary | Czechia | 0.52 | [0.14, 0.90] | .001 |
| | Latvia | Czechia | 0.74 | [0.19, 1.30] | .002 |
| | Italy | United Kingdom | 0.62 | [0.14, 1.10] | .003 |
| | Bosnia and Herzegovina | United Kingdom | 0.81 | [0.13, 1.49] | .009 |
| | Czechia | United Kingdom | 0.43 | [0.01, 0.86] | .042 |
| Working in a hospital is too stressful. | Hungary | United Kingdom | 0.72 | [0.27, 1.18] | < .001 |
| | Czechia | United Kingdom | 0.59 | [0.14, 1.03] | .002 |
| | Bosnia and Herzegovina | United Kingdom | 0.93 | [0.23, 1.63] | .002 |
| | Hungary | Italy | 0.57 | [0.13, 1.01] | .003 |
| | Bosnia and Herzegovina | Italy | 0.77 | [0.08, 1.47] | .019 |
| | Slovakia | United Kingdom | 0.71 | [0.02, 1.39] | .037 |
| The pay in hospital pharmacies is | Czechia | Hungary | 0.61 | [0.27, 0.95] | < .001 |

| Item | Higher mean | Lower mean | Mean difference | 95% CI | $p$ |
| --- | --- | --- | --- | --- | --- |
| inadequate. | | | | | |
| | Czechia | Italy | 0.74 | [0.33, 1.16] | < .001 |
| | Latvia | Italy | 0.83 | [0.21, 1.45] | .002 |
| | Slovenia | Italy | 0.77 | [0.17, 1.37] | .003 |
| | Latvia | Hungary | 0.70 | [0.13, 1.27] | .007 |
| | Slovenia | Hungary | 0.64 | [0.09, 1.19] | .012 |
| | Slovakia | Italy | 0.69 | [0.04, 1.33] | .030 |
| I prefer to work in other pharmacy sectors (community pharmacy, industry and others). | Hungary | Italy | 0.62 | [0.12, 1.12] | .005 |
| Hospital pharmacy offers fewer opportunities for professional growth. | Latvia | United Kingdom | 1.14 | [0.51, 1.78] | < .001 |
| | Bosnia and Herzegovina | United Kingdom | 1.03 | [0.38, 1.67] | < .001 |
| | Hungary | United Kingdom | 0.59 | [0.09, 1.09] | .008 |
| | Latvia | Czechia | 0.66 | [0.11, 1.22] | .009 |
| Hospital work is not flexible enough (working hours, shifts, less opportunity for remote working). | Czechia | Italy | 0.53 | [0.11, 0.96] | .004 |

*Note.* Games–Howell comparisons following a significant Welch ANOVA; only pairs with $p < .05$ are listed.

**Table S3.8**

*Likelihood of Choosing and Overall Attractiveness of Hospital Pharmacy by Country of Study*

| | M (SD) | | | | | | | | Welch ANOVA | | | | |
|---|---|---|---|---|---|---|---|---|---|---|---|---|---|
| Item | Czechia | Hungary | Italy | United Kingdom | Bosnia and Herzegovina | Latvia | Slovenia | Slovakia | $F$ | $df2$ | $p$ | $\eta^2$ | $p$ *(K–W)* |
| Likelihood of choosing hospital pharmacy (1–10) | 6.89 (2.35) | 6.63 (2.41) | 7.44 (2.48) | 7.46 (1.98) | 6.29 (2.30) | 6.00 (1.96) | 6.24 (2.45) | 6.21 (1.92) | 4.17 | 175.29 | < .001 | 0.038 | < .001 |
| Overall attractiveness of hospital pharmacy (1–10) | 7.29 (2.00) | 7.09 (2.09) | 7.72 (2.11) | 7.26 (1.68) | 6.93 (2.38) | 6.44 (2.01) | 6.37 (1.79) | 6.25 (2.03) | 3.84 | 171.35 | < .001 | 0.039 | < .001 |

*Note.* Group sizes: Czechia $n = 181–184$; Hungary $n = 152–153$; Italy $n = 103–108$; United Kingdom $n = 72$; Bosnia and Herzegovina $n = 42$; Latvia $n = 39$; Slovenia $n = 38$; Slovakia $n = 32–33$. Welch's one-way ANOVA with $df1 = 7$; $\eta^2$ from the standard sum-of-squares decomposition. $p$ (K–W) = Kruskal–Wallis test as a sensitivity analysis. The two tests lead to the same conclusion for every item.

**Table S3.9**
*Likelihood of Choosing and Overall Attractiveness of Hospital Pharmacy by Country of Study: Post-Hoc Comparisons*

| Item | Higher mean | Lower mean | Mean difference | 95% CI | $p$ |
| --- | --- | --- | --- | --- | --- |
| Likelihood of choosing hospital pharmacy (1–10) | United Kingdom | Latvia | 1.46 | [0.24, 2.68] | .008 |
| | Italy | Latvia | 1.44 | [0.21, 2.66] | .011 |
| Overall attractiveness of hospital pharmacy (1–10) | Italy | Slovenia | 1.35 | [0.24, 2.46] | .007 |
| | Italy | Slovakia | 1.47 | [0.16, 2.78] | .018 |
| | Italy | Latvia | 1.28 | [0.09, 2.48] | .027 |

*Note.* Games–Howell comparisons following a significant Welch ANOVA; only pairs with $p < .05$ are listed.

**Table S3.10**
*Consideration of a Hospital Pharmacy Career by Country of Study*

| | Mdn (M) | | | | | | | | Kruskal–Wallis | | | | |
|---|---|---|---|---|---|---|---|---|---|---|---|---|---|
| Outcome | Czechia | Hungary | Italy | United Kingdom | Bosnia and Herzegovina | Latvia | Slovenia | Slovakia | $n$ | $H$ | $df$ | $p$ | $\varepsilon^2$ |
| Consideration of a hospital pharmacy career (1–4; 'Not sure' excluded) | 3 (3.16) | 3 (3.11) | 3 (3.29) | 4 (3.54) | 3 (3.19) | 3 (2.83) | 3 (3.07) | 3 (2.95) | 489 | 23.63 | 7 | .001 | 0.048 |

*Note.* Scores are coded from the lowest (1) to the highest response category. Group sizes: Czechia $n = 141$; Hungary $n = 106$; Italy $n = 87$; United Kingdom $n = 54$; Bosnia and Herzegovina $n = 26$; Latvia $n = 29$; Slovenia $n = 27$; Slovakia $n = 19$. $\varepsilon^2 = H / (N - 1)$.

**Table S3.11**
*Consideration of a Hospital Pharmacy Career by Country of Study: Post-Hoc Comparisons*

| Outcome | Higher mean rank | Lower mean rank | $z$ | $p$ *(Dunn)* | $p$ *(DSCF)* | |
|---|---|---|---|---|---|---|
| Consideration of a hospital pharmacy career (1–4; 'Not sure' excluded) | United Kingdom | Latvia | 4.06 | .001 | .001 | |
| | United Kingdom | Hungary | 3.25 | .032 | .018 | |
| | United Kingdom | Slovenia | 2.77 | .156 | .044 | † |

*Note.* Pairwise comparisons following a significant Kruskal–Wallis test. p (Dunn) = Dunn's test with Bonferroni correction; p (DSCF) = Dwass–Steel–Critchlow–Fligner. Primary procedure: Dunn–Bonferroni. Pairs significant under either procedure are listed. † significant under one procedure only (1 pair).

**Figure S3.1**
*Agreement With the Disincentive Statements by Country of Study*

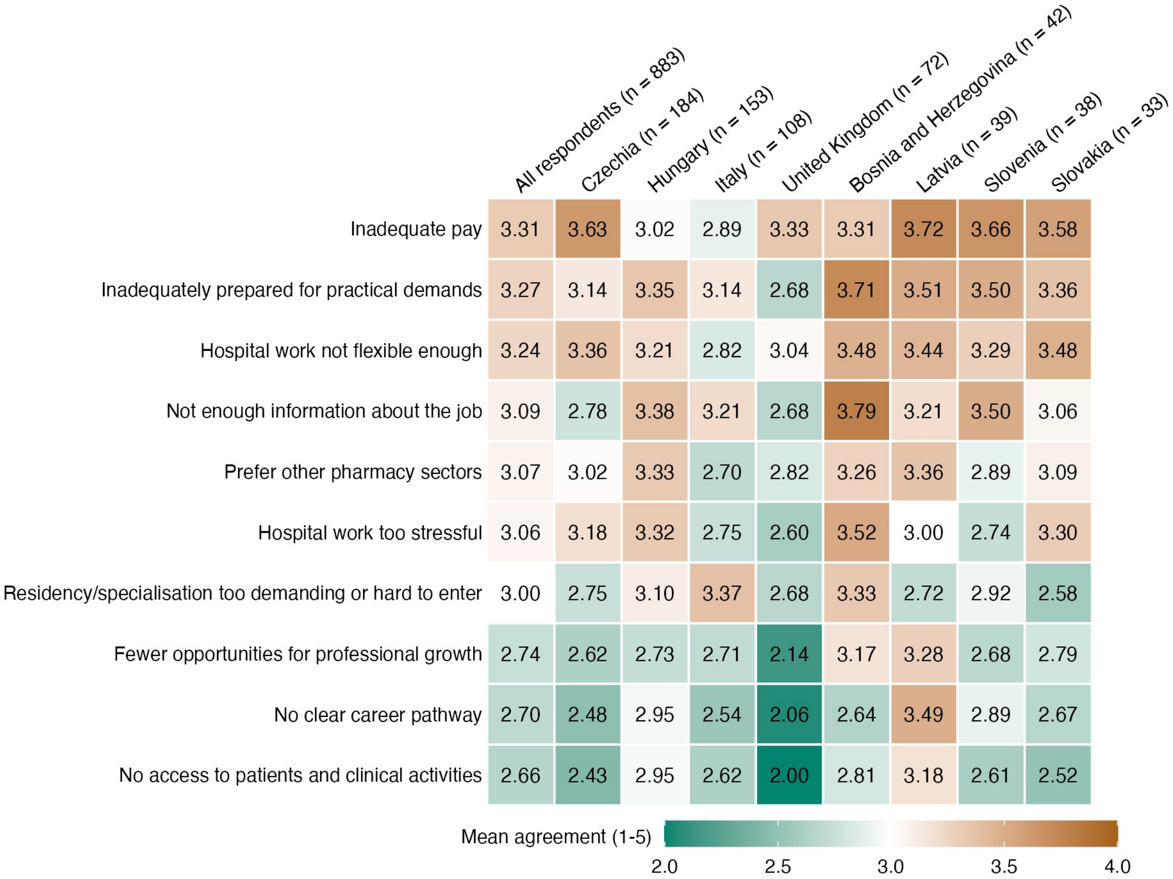


*Note.* Mean agreement with the ten disincentive statements (1 = strongly disagree, 5 = strongly agree) for all respondents and for the eight countries with at least 30 respondents. Statements are ordered by the overall mean.
