## Supplementary file 4. Regional, item, gender and year-of-study analyses; software for "Attracting the next generation of hospital pharmacists: a cross-sectional survey of pharmacy students’ career intentions, motivators and barriers in 35 European countries"

### Supplementary file 4. Full regional comparisons, item-level comparisons, adjustment for knowledge, gender, year of study and software

**Table S4.1**
*Ranking of the Items Within Each Block*

| Item | *M* | *SD* | Homogeneous subset | Differs from |
|---|---|---|---|---|
| *Career-choice drivers* | | | | |
| Personal interests and passions | 4.49 | 0.79 | a | 9 of 9 |
| Working conditions | 4.35 | 0.83 | b | 7 of 9 |
| Skills and abilities | 4.34 | 0.81 | b | 7 of 9 |
| Economic factors | 4.29 | 0.86 | bc | 6 of 9 |
| Work–life balance | 4.21 | 0.93 | cd | 7 of 9 |
| Career advancement opportunities | 4.13 | 0.93 | de | 7 of 9 |
| Social impact and values | 4.10 | 0.96 | e | 8 of 9 |
| Job market demand | 3.94 | 0.99 | f | 9 of 9 |
| Educational opportunities | 3.79 | 1.10 | g | 9 of 9 |
| Influence of family and peers | 2.50 | 1.30 | h | 9 of 9 |
| *Motivators specific to hospital pharmacy* | | | | |
| Job stability | 4.44 | 0.81 | a | 7 of 7 |
| Professional growth, the opportunity to specialise and further education | 4.33 | 0.89 | b | 6 of 7 |
| Opportunity to influence patient care | 4.29 | 0.93 | bc | 5 of 7 |
| Opportunity to work directly with other healthcare professionals and multi-professional teams | 4.20 | 0.97 | cd | 2 of 7 |
| Access to modern technology and pharmaceuticals | 4.17 | 0.95 | d | 3 of 7 |
| Salary | 4.16 | 0.97 | d | 3 of 7 |
| Work environment in the hospital | 4.15 | 1.01 | d | 3 of 7 |

| Item | *M* | *SD* | Homogeneous subset | Differs from |
|---|---|---|---|---|
| Diverse work activities within the hospital pharmacy | 4.14 | 0.89 | d | 3 of 7 |
| *Disincentives* | | | | |
| The pay in hospital pharmacies is inadequate. | 3.31 | 1.13 | a | 7 of 9 |
| I feel inadequately prepared for the practical demands of hospital pharmacy. | 3.27 | 1.16 | a | 7 of 9 |
| Hospital work is not flexible enough (working hours, shifts, less opportunity for remote working). | 3.24 | 1.15 | ab | 6 of 9 |
| I do not have enough information about what the job of a hospital pharmacist entails. | 3.09 | 1.24 | bc | 5 of 9 |
| I prefer to work in other pharmacy sectors (community pharmacy, industry and others). | 3.07 | 1.32 | c | 6 of 9 |
| Working in a hospital is too stressful. | 3.06 | 1.15 | c | 6 of 9 |
| The residency programme/specialisation programme is too demanding and/or too difficult to enroll in. | 3.00 | 1.09 | c | 6 of 9 |
| Hospital pharmacy offers fewer opportunities for professional growth. | 2.74 | 1.20 | d | 7 of 9 |
| I do not see a clear career pathway/progression path in the hospital pharmacy sector. | 2.70 | 1.19 | d | 7 of 9 |
| I do not see access to the patient and clinical activities of a hospital pharmacist. | 2.66 | 1.18 | d | 7 of 9 |

*Note.* Items ordered by mean within each block; complete cases ($n = 858–883$). One-way repeated-measures ANOVA, Greenhouse–Geisser corrected: Career-choice drivers: $F(7.07, 6238.25) = 390.16$, $p < .001$, $\eta^2 p = 0.307$; Motivators specific to hospital pharmacy: $F(5.85, 5016.65) = 16.94$, $p < .001$, $\eta^2 p = 0.019$; Disincentives: $F(7.82, 6894.41) = 48.80$, $p < .001$, $\eta^2 p = 0.052$. Pairwise paired t-tests with Holm adjustment within each block (Tables S4.2–S4.4); items sharing a letter do not differ at $p < .05$ (letters assigned from the highest mean). “Differs from” = number of other items of the block from which the item differs. Tables S4.2–S4.4 use shortened item labels.

**Table S4.2**
*Pairwise Comparisons Between Career-Choice Drivers*

| Item 1 (higher mean) | Item 2 | Mean difference | 95% CI | $t$ | p (Holm) | dz | p (Wilcoxon) |
|---|---|---|---|---|---|---|---|
| Personal interests and passions | Working conditions | 0.14 | [0.07, 0.20] | 3.95 | < .001 | 0.13 | .001 |
| | Skills and abilities | 0.15 | [0.09, 0.21] | 4.71 | < .001 | 0.16 | < .001 |
| | Economic factors | 0.20 | [0.12, 0.28] | 5.13 | < .001 | 0.17 | < .001 |
| | Work–life balance | 0.28 | [0.20, 0.36] | 6.98 | < .001 | 0.24 | < .001 |
| | Career advancement opportunities | 0.36 | [0.29, 0.43] | 10.02 | < .001 | 0.34 | < .001 |
| | Social impact and values | 0.39 | [0.32, 0.46] | 10.66 | < .001 | 0.36 | < .001 |
| | Job market demand | 0.55 | [0.47, 0.63] | 13.14 | < .001 | 0.44 | < .001 |
| | Educational opportunities | 0.70 | [0.62, 0.78] | 17.66 | < .001 | 0.59 | < .001 |
| | Influence of family and peers | 1.99 | [1.89, 2.09] | 38.54 | < .001 | 1.30 | < .001 |
| Working conditions | Skills and abilities | 0.01 | [−0.06, 0.08] | 0.33 | .754 | 0.01 | .734 |
| | Economic factors | 0.07 | [−0.00, 0.13] | 1.90 | .232 | 0.06 | .289 |
| | Work–life balance | 0.14 | [0.08, 0.21] | 4.44 | < .001 | 0.15 | < .001 |
| | Career advancement opportunities | 0.22 | [0.16, 0.29] | 6.45 | < .001 | 0.22 | < .001 |
| | Social impact and values | 0.25 | [0.18, 0.32] | 7.18 | < .001 | 0.24 | < .001 |
| | Job market demand | 0.41 | [0.34, 0.49] | 10.52 | < .001 | 0.35 | < .001 |
| | Educational opportunities | 0.56 | [0.48, 0.65] | 13.13 | < .001 | 0.44 | < .001 |
| | Influence of family and peers | 1.86 | [1.76, 1.95] | 37.88 | < .001 | 1.27 | < .001 |
| Skills and abilities | Economic factors | 0.05 | [−0.02, 0.13] | 1.50 | .400 | 0.05 | .399 |
| | Work–life balance | 0.13 | [0.06, 0.21] | 3.47 | .005 | 0.12 | .003 |
| | Career advancement opportunities | 0.21 | [0.14, 0.28] | 5.96 | < .001 | 0.20 | < .001 |
| | Social impact and values | 0.24 | [0.17, 0.31] | 6.69 | < .001 | 0.23 | < .001 |

| Item 1 (higher mean) | Item 2 | Mean difference | 95% CI | $t$ | p (Holm) | dz | p (Wilcoxon) |
|---|---|---|---|---|---|---|---|
| | Job market demand | 0.40 | [0.33, 0.48] | 10.77 | < .001 | 0.36 | < .001 |
| | Educational opportunities | 0.55 | [0.47, 0.63] | 13.98 | < .001 | 0.47 | < .001 |
| | Influence of family and peers | 1.84 | [1.75, 1.94] | 37.30 | < .001 | 1.26 | < .001 |
| Economic factors | Work–life balance | 0.08 | [0.01, 0.15] | 2.21 | .165 | 0.07 | .141 |
| | Career advancement opportunities | 0.16 | [0.08, 0.23] | 4.18 | < .001 | 0.14 | < .001 |
| | Social impact and values | 0.19 | [0.11, 0.27] | 4.55 | < .001 | 0.15 | < .001 |
| | Job market demand | 0.35 | [0.29, 0.41] | 11.20 | < .001 | 0.38 | < .001 |
| | Educational opportunities | 0.50 | [0.41, 0.59] | 11.04 | < .001 | 0.37 | < .001 |
| | Influence of family and peers | 1.79 | [1.70, 1.88] | 37.55 | < .001 | 1.26 | < .001 |
| Work–life balance | Career advancement opportunities | 0.08 | [0.00, 0.16] | 2.02 | .217 | 0.07 | .141 |
| | Social impact and values | 0.11 | [0.04, 0.19] | 2.90 | .027 | 0.10 | .016 |
| | Job market demand | 0.27 | [0.19, 0.35] | 6.67 | < .001 | 0.22 | < .001 |
| | Educational opportunities | 0.42 | [0.33, 0.51] | 9.08 | < .001 | 0.31 | < .001 |
| | Influence of family and peers | 1.71 | [1.62, 1.80] | 36.68 | < .001 | 1.23 | < .001 |
| Career advancement opportunities | Social impact and values | 0.03 | [−0.04, 0.10] | 0.88 | .754 | 0.03 | .538 |
| | Job market demand | 0.19 | [0.11, 0.27] | 4.78 | < .001 | 0.16 | < .001 |
| | Educational opportunities | 0.34 | [0.26, 0.42] | 8.85 | < .001 | 0.30 | < .001 |
| | Influence of family and peers | 1.63 | [1.53, 1.73] | 31.46 | < .001 | 1.06 | < .001 |
| Social impact and values | Job market demand | 0.16 | [0.08, 0.24] | 3.75 | .002 | 0.13 | .003 |
| | Educational opportunities | 0.31 | [0.23, 0.39] | 7.32 | < .001 | 0.25 | < .001 |
| | Influence of family and peers | 1.60 | [1.50, 1.70] | 31.41 | < .001 | 1.06 | < .001 |
| Job market demand | Educational opportunities | 0.15 | [0.06, 0.24] | 3.31 | .008 | 0.11 | .005 |
| | Influence of family and peers | 1.44 | [1.34, 1.54] | 28.89 | < .001 | 0.97 | < .001 |

| Item 1 (higher mean) | Item 2 | Mean difference | 95% CI | $t$ | p (Holm) | dz | p (Wilcoxon) |
| --- | --- | --- | --- | --- | --- | --- | --- |
| Educational opportunities | Influence of family and peers | 1.29 | [1.19, 1.39] | 24.72 | < .001 | 0.83 | < .001 |

*Note.* Paired t-tests, n = 883, df = 882; 45 pairs. Mean difference = Item 1 − Item 2; dz = Cohen's dz. p values Holm-adjusted within the block; p (Wilcoxon) = Wilcoxon signed-rank test, same adjustment, as a sensitivity analysis. The two tests lead to the same conclusion for every pair.

**Table S4.3**
*Pairwise Comparisons Between Motivators Specific to Hospital Pharmacy*

| Item 1 (higher mean) | Item 2 | Mean difference | 95% CI | $t$ | p (Holm) | dz | p (Wilcoxon) | |
|---|---|---|---|---|---|---|---|---|
| Job stability | Professional growth and specialisation | 0.11 | [0.05, 0.18] | 3.53 | .007 | 0.12 | .012 | |
| | Influence on patient care | 0.15 | [0.08, 0.22] | 4.38 | < .001 | 0.15 | < .001 | |
| | Work in multi-professional teams | 0.24 | [0.16, 0.31] | 6.05 | < .001 | 0.21 | < .001 | |
| | Modern technology and pharmaceuticals | 0.27 | [0.21, 0.34] | 8.15 | < .001 | 0.28 | < .001 | |
| | Salary | 0.28 | [0.22, 0.34] | 9.28 | < .001 | 0.32 | < .001 | |
| | Work environment in the hospital | 0.29 | [0.22, 0.36] | 8.16 | < .001 | 0.28 | < .001 | |
| | Diverse work activities | 0.31 | [0.23, 0.38] | 8.37 | < .001 | 0.29 | < .001 | |
| Professional growth and specialisation | Influence on patient care | 0.04 | [−0.03, 0.10] | 1.15 | 1.000 | 0.04 | 1.000 | |
| | Work in multi-professional teams | 0.12 | [0.06, 0.19] | 3.60 | .005 | 0.12 | .004 | |
| | Modern technology and pharmaceuticals | 0.16 | [0.10, 0.22] | 5.14 | < .001 | 0.18 | < .001 | |
| | Salary | 0.17 | [0.09, 0.25] | 4.15 | < .001 | 0.14 | < .001 | |
| | Work environment in the hospital | 0.17 | [0.10, 0.25] | 4.38 | < .001 | 0.15 | < .001 | |
| | Diverse work activities | 0.19 | [0.13, 0.26] | 5.69 | < .001 | 0.19 | < .001 | |
| Influence on patient care | Work in multi-professional teams | 0.09 | [0.02, 0.15] | 2.57 | .122 | 0.09 | .049 | † |
| | Modern technology and pharmaceuticals | 0.12 | [0.05, 0.20] | 3.21 | .019 | 0.11 | .004 | |
| | Salary | 0.13 | [0.05, 0.21] | 3.17 | .020 | 0.11 | .009 | |
| | Work environment in the hospital | 0.14 | [0.06, 0.21] | 3.67 | .004 | 0.13 | < .001 | |
| | Diverse work activities | 0.15 | [0.08, 0.22] | 4.27 | < .001 | 0.15 | < .001 | |
| Work in multi-professional teams | Modern technology and pharmaceuticals | 0.04 | [−0.03, 0.11] | 1.06 | 1.000 | 0.04 | 1.000 | |
| | Salary | 0.04 | [−0.05, 0.13] | 0.96 | 1.000 | 0.03 | 1.000 | |
| | Work environment in the hospital | 0.05 | [−0.03, 0.13] | 1.24 | 1.000 | 0.04 | 1.000 | |

| Item 1 (higher mean) | Item 2 | Mean difference | 95% CI | $t$ | p (Holm) | dz | p (Wilcoxon) |
|---|---|---|---|---|---|---|---|
| | Diverse work activities | 0.07 | [0.00, 0.14] | 2.00 | .501 | 0.07 | .231 |
| Modern technology and pharmaceuticals | Salary | 0.01 | [−0.07, 0.09] | 0.17 | 1.000 | 0.01 | 1.000 |
| | Work environment in the hospital | 0.01 | [−0.06, 0.09] | 0.33 | 1.000 | 0.01 | 1.000 |
| | Diverse work activities | 0.03 | [−0.04, 0.10] | 0.85 | 1.000 | 0.03 | 1.000 |
| Salary | Work environment in the hospital | 0.01 | [−0.07, 0.08] | 0.15 | 1.000 | 0.01 | 1.000 |
| | Diverse work activities | 0.02 | [−0.06, 0.11] | 0.57 | 1.000 | 0.02 | 1.000 |
| Work environment in the hospital | Diverse work activities | 0.02 | [−0.06, 0.10] | 0.47 | 1.000 | 0.02 | 1.000 |

*Note.* Paired t-tests, n = 858, df = 857; 28 pairs. Mean difference = Item 1 − Item 2; dz = Cohen's dz. p values Holm-adjusted within the block; p (Wilcoxon) = Wilcoxon signed-rank test, same adjustment, as a sensitivity analysis. † conclusion differs between the two tests (1 pair).

**Table S4.4**
*Pairwise Comparisons Between Disincentive Statements*

| Item 1 (higher mean) | Item 2 | Mean difference | 95% CI | $t$ | p (Holm) | dz | p (Wilcoxon) |
|---|---|---|---|---|---|---|---|
| Inadequate pay | Inadequately prepared for practical demands | 0.04 | [−0.05, 0.14] | 0.87 | 1.000 | 0.03 | 1.000 |
| | Hospital work not flexible enough | 0.07 | [−0.01, 0.16] | 1.67 | 1.000 | 0.06 | 1.000 |
| | Not enough information about the job | 0.22 | [0.11, 0.32] | 4.05 | < .001 | 0.14 | .002 |
| | Prefer other pharmacy sectors | 0.24 | [0.14, 0.34] | 4.72 | < .001 | 0.16 | < .001 |
| | Hospital work too stressful | 0.25 | [0.16, 0.34] | 5.43 | < .001 | 0.18 | < .001 |
| | Residency/specialisation too demanding or hard to enter | 0.31 | [0.21, 0.41] | 6.18 | < .001 | 0.21 | < .001 |
| | Fewer opportunities for professional growth | 0.57 | [0.48, 0.66] | 12.11 | < .001 | 0.41 | < .001 |
| | No clear career pathway | 0.61 | [0.52, 0.70] | 13.38 | < .001 | 0.45 | < .001 |
| | No access to patients and clinical activities | 0.64 | [0.55, 0.74] | 13.02 | < .001 | 0.44 | < .001 |
| Inadequately prepared for practical demands | Hospital work not flexible enough | 0.03 | [−0.07, 0.12] | 0.56 | 1.000 | 0.02 | 1.000 |
| | Not enough information about the job | 0.17 | [0.09, 0.25] | 4.25 | < .001 | 0.14 | < .001 |
| | Prefer other pharmacy sectors | 0.19 | [0.09, 0.30] | 3.53 | .006 | 0.12 | .006 |
| | Hospital work too stressful | 0.21 | [0.11, 0.30] | 4.30 | < .001 | 0.14 | < .001 |
| | Residency/specialisation too demanding or hard to enter | 0.26 | [0.18, 0.35] | 6.07 | < .001 | 0.20 | < .001 |
| | Fewer opportunities for professional growth | 0.53 | [0.43, 0.63] | 10.35 | < .001 | 0.35 | < .001 |
| | No clear career pathway | 0.57 | [0.48, 0.66] | 11.92 | < .001 | 0.40 | < .001 |
| | No access to patients and clinical activities | 0.60 | [0.51, 0.69] | 12.75 | < .001 | 0.43 | < .001 |

| Item 1 (higher mean) | Item 2 | Mean difference | 95% CI | $t$ | p (Holm) | dz | p (Wilcoxon) |
|---|---|---|---|---|---|---|---|
| Hospital work not flexible enough | Not enough information about the job | 0.15 | [0.05, 0.25] | 2.88 | .053 | 0.10 | .086 |
| | Prefer other pharmacy sectors | 0.17 | [0.07, 0.26] | 3.46 | .008 | 0.12 | .008 |
| | Hospital work too stressful | 0.18 | [0.10, 0.26] | 4.31 | < .001 | 0.15 | < .001 |
| | Residency/specialisation too demanding or hard to enter | 0.24 | [0.14, 0.33] | 4.96 | < .001 | 0.17 | < .001 |
| | Fewer opportunities for professional growth | 0.50 | [0.41, 0.59] | 11.08 | < .001 | 0.37 | < .001 |
| | No clear career pathway | 0.54 | [0.45, 0.63] | 11.59 | < .001 | 0.39 | < .001 |
| | No access to patients and clinical activities | 0.57 | [0.48, 0.67] | 11.58 | < .001 | 0.39 | < .001 |
| Not enough information about the job | Prefer other pharmacy sectors | 0.02 | [−0.09, 0.13] | 0.35 | 1.000 | 0.01 | 1.000 |
| | Hospital work too stressful | 0.04 | [−0.07, 0.14] | 0.67 | 1.000 | 0.02 | 1.000 |
| | Residency/specialisation too demanding or hard to enter | 0.09 | [−0.00, 0.18] | 1.96 | .603 | 0.07 | .374 |
| | Fewer opportunities for professional growth | 0.35 | [0.25, 0.46] | 6.70 | < .001 | 0.23 | < .001 |
| | No clear career pathway | 0.40 | [0.30, 0.49] | 8.19 | < .001 | 0.28 | < .001 |
| | No access to patients and clinical activities | 0.43 | [0.33, 0.52] | 8.75 | < .001 | 0.29 | < .001 |
| Prefer other pharmacy sectors | Hospital work too stressful | 0.02 | [−0.08, 0.11] | 0.34 | 1.000 | 0.01 | 1.000 |
| | Residency/specialisation too demanding or hard to enter | 0.07 | [−0.03, 0.18] | 1.33 | 1.000 | 0.04 | 1.000 |
| | Fewer opportunities for professional growth | 0.33 | [0.24, 0.43] | 6.90 | < .001 | 0.23 | < .001 |
| | No clear career pathway | 0.38 | [0.28, 0.47] | 7.96 | < .001 | 0.27 | < .001 |
| | No access to patients and clinical activities | 0.41 | [0.31, 0.51] | 7.83 | < .001 | 0.26 | < .001 |
| Hospital work too stressful | Residency/specialisation too demanding | 0.06 | [−0.04, 0.15] | 1.18 | 1.000 | 0.04 | 1.000 |

| Item 1 (higher mean) | Item 2 | Mean difference | 95% CI | $t$ | p (Holm) | dz | p (Wilcoxon) |
|---|---|---|---|---|---|---|---|
| | or hard to enter | | | | | | |
| | Fewer opportunities for professional growth | 0.32 | [0.22, 0.41] | 6.66 | < .001 | 0.22 | < .001 |
| | No clear career pathway | 0.36 | [0.27, 0.45] | 7.71 | < .001 | 0.26 | < .001 |
| | No access to patients and clinical activities | 0.39 | [0.30, 0.49] | 7.98 | < .001 | 0.27 | < .001 |
| Residency/specialisation too demanding or hard to enter | Fewer opportunities for professional growth | 0.26 | [0.16, 0.36] | 5.12 | < .001 | 0.17 | < .001 |
| | No clear career pathway | 0.31 | [0.21, 0.40] | 6.52 | < .001 | 0.22 | < .001 |
| | No access to patients and clinical activities | 0.34 | [0.25, 0.43] | 7.29 | < .001 | 0.25 | < .001 |
| Fewer opportunities for professional growth | No clear career pathway | 0.04 | [−0.04, 0.13] | 0.97 | 1.000 | 0.03 | 1.000 |
| | No access to patients and clinical activities | 0.07 | [−0.02, 0.17] | 1.52 | 1.000 | 0.05 | 1.000 |
| No clear career pathway | No access to patients and clinical activities | 0.03 | [−0.04, 0.10] | 0.81 | 1.000 | 0.03 | 1.000 |

*Note.* Paired t-tests, $n = 883$, $df = 882$; 45 pairs. Mean difference = Item 1 − Item 2; dz = Cohen's dz. p values Holm-adjusted within the block; p (Wilcoxon) = Wilcoxon signed-rank test, same adjustment, as a sensitivity analysis. The two tests lead to the same conclusion for every pair.

**Table S4.5**

*Importance of Career-Choice Drivers by Region of Study*

| | M (SD) | | | | | Welch ANOVA | | | | |
|---|---|---|---|---|---|---|---|---|---|---|
| Item | Central Europe | Eastern Europe | Southeastern Europe | Southern Europe | Western Europe | $F$ | $df2$ | $p$ | $\eta^2$ | $p$ *(K–W)* |
| Personal interests and passions | 4.45 (0.79) | 4.50 (0.72) | 4.45 (0.87) | 4.56 (0.80) | 4.58 (0.77) | 0.94 | 248.17 | .439 | 0.004 | .186 |
| Skills and abilities | 4.34 (0.81) | 4.27 (0.73) | 4.42 (0.85) | 4.24 (0.86) | 4.38 (0.79) | 0.92 | 248.32 | .455 | 0.004 | .193 |
| Job market demand | 3.91 (0.95) | 4.21 (0.99) | 3.89 (1.01) | 4.06 (0.94) | 3.83 (1.12) | 2.10 | 243.45 | .081 | 0.010 | .048 |
| Economic factors | 4.32 (0.83) | 4.42 (0.78) | 4.33 (0.86) | 4.26 (0.84) | 4.06 (1.04) | 2.11 | 245.35 | .080 | 0.012 | .121 |
| Educational opportunities | 3.70 (1.10) | 4.10 (0.82) | 4.01 (1.14) | 3.91 (1.03) | 3.62 (1.18) | 5.11 | 254.78 | < .001 | 0.021 | .001 |
| Influence of family and peers | 2.55 (1.32) | 2.44 (1.28) | 2.51 (1.29) | 2.29 (1.33) | 2.54 (1.23) | 0.97 | 248.37 | .423 | 0.005 | .270 |
| Work–life balance | 4.19 (0.95) | 4.06 (0.92) | 4.31 (0.91) | 4.17 (0.91) | 4.23 (0.91) | 0.93 | 248.55 | .445 | 0.004 | .275 |
| Social impact and values | 4.00 (0.99) | 4.10 (0.86) | 4.24 (0.93) | 4.15 (1.01) | 4.22 (0.81) | 2.65 | 252.41 | .034 | 0.012 | .031 |
| Career advancement opportunities | 4.03 (0.92) | 4.21 (0.81) | 4.38 (0.88) | 4.21 (0.94) | 4.05 (1.03) | 4.51 | 248.90 | .002 | 0.019 | < .001 |
| Working conditions | 4.31 (0.84) | 4.18 (0.78) | 4.51 (0.78) | 4.43 (0.83) | 4.35 (0.83) | 2.75 | 249.26 | .029 | 0.012 | .004 |

*Note.* Group sizes: Central Europe $n = 430$; Eastern Europe $n = 62$; Southeastern Europe $n = 141$; Southern Europe $n = 117$; Western Europe $n = 120$. Welch's one-way ANOVA with $df1 = 4$; $\eta^2$ from the standard sum-of-squares decomposition. $p$ (K–W) = Kruskal–Wallis test as a sensitivity analysis.

**Table S4.6**
*Importance of Career-Choice Drivers by Region of Study: Post-Hoc Comparisons*

| Item | Higher mean | Lower mean | Mean difference | 95% CI | $p$ |
| --- | --- | --- | --- | --- | --- |
| Educational opportunities | Eastern Europe | Central Europe | 0.40 | [0.07, 0.72] | .009 |
| | Eastern Europe | Western Europe | 0.48 | [0.07, 0.89] | .014 |
| | Southeastern Europe | Central Europe | 0.31 | [0.01, 0.62] | .036 |
| | Southeastern Europe | Western Europe | 0.40 | [0.00, 0.79] | .048 |
| Social impact and values | no significant pairwise difference | | | | |
| Career advancement opportunities | Southeastern Europe | Central Europe | 0.35 | [0.11, 0.58] | < .001 |
| Working conditions | Southeastern Europe | Eastern Europe | 0.33 | [0.00, 0.66] | .046 |

*Note.* Games–Howell comparisons following a significant Welch ANOVA; only pairs with $p < .05$ are listed.

**Table S4.7**
*Importance of Motivators Specific to Hospital Pharmacy by Region of Study*

| | M (SD) | | | | | Welch ANOVA | | | | |
|---|---|---|---|---|---|---|---|---|---|---|
| Item | Central Europe | Eastern Europe | Southeastern Europe | Southern Europe | Western Europe | $F$ | $df2$ | $p$ | $\eta^2$ | $p$ *(K–W)* |
| Diverse work activities within the hospital pharmacy | 4.10 (0.89) | 4.18 (0.78) | 4.11 (0.90) | 4.21 (0.84) | 4.15 (0.95) | 0.43 | 249.16 | .786 | 0.002 | .802 |
| Opportunity to work directly with other healthcare professionals and multi-professional teams | 4.11 (1.05) | 4.39 (0.82) | 4.33 (0.88) | 4.37 (0.85) | 4.17 (0.92) | 3.25 | 256.11 | .013 | 0.014 | .041 |
| Access to modern technology and pharmaceuticals | 4.13 (0.96) | 4.56 (0.64) | 4.35 (0.91) | 4.35 (0.85) | 3.80 (1.01) | 11.94 | 259.62 | < .001 | 0.046 | < .001 |
| Professional growth, the opportunity to specialise and further education | 4.23 (0.91) | 4.61 (0.64) | 4.51 (0.82) | 4.43 (0.82) | 4.25 (0.98) | 6.23 | 256.64 | < .001 | 0.023 | < .001 |
| Job stability | 4.38 (0.83) | 4.55 (0.59) | 4.65 (0.77) | 4.50 (0.71) | 4.28 (0.90) | 4.70 | 257.22 | .001 | 0.021 | < .001 |
| Opportunity to influence patient care | 4.15 (0.99) | 4.31 (0.78) | 4.52 (0.82) | 4.42 (0.85) | 4.34 (0.97) | 5.56 | 254.36 | < .001 | 0.024 | < .001 |
| Salary | 4.12 (0.99) | 4.39 (0.73) | 4.38 (0.87) | 4.23 (0.88) | 3.89 (1.14) | 5.30 | 255.42 | < .001 | 0.024 | .002 |
| Work environment in the hospital | 4.05 (1.08) | 4.23 (0.93) | 4.27 (1.01) | 4.18 (0.94) | 4.25 (0.88) | 1.87 | 252.52 | .117 | 0.009 | .137 |

*Note.* Group sizes: Central Europe $n$ = 420–423; Eastern Europe $n$ = 62; Southeastern Europe $n$ = 139–141; Southern Europe $n$ = 113–115; Western Europe $n$ = 119–120. Welch's one-way ANOVA with $df1$ = 4; $\eta^2$ from the standard sum-of-squares decomposition. $p$ (K–W) = Kruskal–Wallis test as a sensitivity analysis.

**Table S4.8**
*Importance of Motivators Specific to Hospital Pharmacy by Region of Study: Post-Hoc Comparisons*

| Item | Higher mean | Lower mean | Mean difference | 95% CI | $p$ |
| --- | --- | --- | --- | --- | --- |
| Opportunity to work directly with other healthcare professionals and multi-professional teams | no significant pairwise difference | | | | |
| Access to modern technology and pharmaceuticals | Eastern Europe | Western Europe | 0.76 | [0.43, 1.10] | < .001 |
| | Southeastern Europe | Western Europe | 0.55 | [0.23, 0.88] | < .001 |
| | Eastern Europe | Central Europe | 0.44 | [0.18, 0.70] | < .001 |
| | Southern Europe | Western Europe | 0.55 | [0.21, 0.88] | < .001 |
| | Central Europe | Western Europe | 0.33 | [0.04, 0.61] | .015 |
| Professional growth, the opportunity to specialise and further education | Eastern Europe | Central Europe | 0.38 | [0.12, 0.64] | < .001 |
| | Southeastern Europe | Central Europe | 0.28 | [0.05, 0.50] | .007 |
| | Eastern Europe | Western Europe | 0.36 | [0.03, 0.69] | .026 |
| Job stability | Southeastern Europe | Central Europe | 0.27 | [0.06, 0.48] | .004 |
| | Southeastern Europe | Western Europe | 0.36 | [0.07, 0.65] | .006 |
| Opportunity to influence patient care | Southeastern Europe | Central Europe | 0.37 | [0.14, 0.60] | < .001 |
| | Southern Europe | Central Europe | 0.27 | [0.01, 0.53] | .035 |
| Salary | Southeastern Europe | Western Europe | 0.48 | [0.13, 0.83] | .002 |
| | Eastern Europe | Western Europe | 0.50 | [0.11, 0.88] | .005 |
| | Southeastern Europe | Central Europe | 0.26 | [0.01, 0.50] | .031 |

*Note.* Games–Howell comparisons following a significant Welch ANOVA; only pairs with $p < .05$ are listed.

**Table S4.9**
*Agreement With Disincentive Statements by Region of Study*

| | M (SD) | | | | | Welch ANOVA | | | | |
|---|---|---|---|---|---|---|---|---|---|---|
| Item | Central Europe | Eastern Europe | Southeastern Europe | Southern Europe | Western Europe | $F$ | $df2$ | $p$ | $\eta^2$ | $p$ *(K–W)* |
| I do not have enough information about what the job of a hospital pharmacist entails. | 3.10 (1.23) | 3.05 (1.18) | 3.40 (1.16) | 3.19 (1.35) | 2.60 (1.14) | 8.23 | 247.90 | < .001 | 0.033 | < .001 |
| I feel inadequately prepared for the practical demands of hospital pharmacy. | 3.29 (1.13) | 3.55 (1.02) | 3.52 (1.19) | 3.16 (1.11) | 2.79 (1.19) | 7.82 | 248.36 | < .001 | 0.037 | < .001 |
| The residency programme/specialisation programme is too demanding and/or too difficult to enroll in. | 2.88 (1.00) | 2.81 (1.02) | 3.18 (1.15) | 3.35 (1.21) | 2.89 (1.04) | 5.46 | 242.50 | < .001 | 0.029 | < .001 |
| I do not see a clear career pathway/progression path in the hospital pharmacy sector. | 2.73 (1.18) | 3.13 (1.12) | 2.87 (1.20) | 2.57 (1.27) | 2.20 (1.04) | 10.05 | 248.01 | < .001 | 0.039 | < .001 |
| I do not see access to the patient and clinical activities of a hospital pharmacist. | 2.67 (1.17) | 2.98 (1.03) | 2.96 (1.27) | 2.68 (1.17) | 2.09 (1.00) | 13.03 | 251.07 | < .001 | 0.048 | < .001 |
| Working in a hospital is too stressful. | 3.18 (1.11) | 2.90 (1.11) | 3.21 (1.19) | 2.81 (1.22) | 2.70 (1.08) | 6.63 | 245.34 | < .001 | 0.029 | < .001 |
| The pay in hospital pharmacies is inadequate. | 3.41 (1.06) | 3.35 (1.12) | 3.43 (1.15) | 2.92 (1.17) | 3.12 (1.23) | 5.27 | 242.01 | < .001 | 0.026 | < .001 |
| I prefer to work in other pharmacy sectors (community pharmacy, industry and others). | 3.13 (1.31) | 3.06 (1.19) | 3.48 (1.26) | 2.75 (1.34) | 2.70 (1.33) | 7.90 | 248.65 | < .001 | 0.036 | < .001 |
| Hospital pharmacy offers fewer opportunities for professional growth. | 2.70 (1.16) | 2.94 (1.11) | 3.18 (1.13) | 2.78 (1.37) | 2.18 (1.11) | 13.60 | 246.23 | < .001 | 0.054 | < .001 |
| Hospital work is not flexible enough (working hours, shifts, less opportunity for remote working). | 3.29 (1.10) | 3.21 (1.20) | 3.48 (1.19) | 2.91 (1.21) | 3.02 (1.14) | 4.88 | 242.17 | < .001 | 0.024 | < .001 |

*Note.* Group sizes: Central Europe $n = 430$; Eastern Europe $n = 62$; Southeastern Europe $n = 141$; Southern Europe $n = 117$; Western Europe $n = 120$. Welch's one-way ANOVA with $df1 = 4$; $\eta^2$ from the standard sum-of-squares decomposition. $p$ (K–W) = Kruskal–Wallis test as a sensitivity analysis.

**Table S4.10**

*Agreement With Disincentive Statements by Region of Study: Post-Hoc Comparisons*

| Item | Higher mean | Lower mean | Mean difference | 95% CI | $p$ |
|---|---|---|---|---|---|
| I do not have enough information about what the job of a hospital pharmacist entails. | Southeastern Europe | Western Europe | 0.80 | [0.41, 1.20] | < .001 |
| | Central Europe | Western Europe | 0.50 | [0.17, 0.83] | < .001 |
| | Southern Europe | Western Europe | 0.59 | [0.14, 1.04] | .003 |
| I feel inadequately prepared for the practical demands of hospital pharmacy. | Southeastern Europe | Western Europe | 0.73 | [0.33, 1.14] | < .001 |
| | Eastern Europe | Western Europe | 0.76 | [0.29, 1.22] | < .001 |
| | Central Europe | Western Europe | 0.50 | [0.16, 0.83] | < .001 |
| The residency programme/specialisation programme is too demanding and/or too difficult to enroll in. | Southern Europe | Central Europe | 0.47 | [0.14, 0.81] | .001 |
| | Southern Europe | Eastern Europe | 0.54 | [0.07, 1.02] | .016 |
| | Southern Europe | Western Europe | 0.46 | [0.05, 0.86] | .017 |
| | Southeastern Europe | Central Europe | 0.30 | [0.00, 0.60] | .048 |
| I do not see a clear career pathway/progression path in the hospital pharmacy sector. | Eastern Europe | Western Europe | 0.93 | [0.45, 1.40] | < .001 |
| | Southeastern Europe | Western Europe | 0.67 | [0.29, 1.05] | < .001 |
| | Central Europe | Western Europe | 0.53 | [0.22, 0.83] | < .001 |
| | Eastern Europe | Southern Europe | 0.56 | [0.05, 1.07] | .025 |
| I do not see access to the patient and clinical activities of a hospital pharmacist. | Southeastern Europe | Western Europe | 0.87 | [0.48, 1.25] | < .001 |
| | Central Europe | Western Europe | 0.58 | [0.29, 0.88] | < .001 |

| Item | Higher mean | Lower mean | Mean difference | 95% CI | $p$ |
|---|---|---|---|---|---|
| | Eastern Europe | Western Europe | 0.89 | [0.45, 1.33] | < .001 |
| | Southern Europe | Western Europe | 0.58 | [0.20, 0.97] | < .001 |
| Working in a hospital is too stressful. | Central Europe | Western Europe | 0.48 | [0.17, 0.79] | < .001 |
| | Southeastern Europe | Western Europe | 0.51 | [0.12, 0.89] | .004 |
| | Central Europe | Southern Europe | 0.37 | [0.03, 0.72] | .027 |
| The pay in hospital pharmacies is inadequate. | Central Europe | Southern Europe | 0.49 | [0.16, 0.82] | < .001 |
| | Southeastern Europe | Southern Europe | 0.50 | [0.10, 0.90] | .006 |
| I prefer to work in other pharmacy sectors (community pharmacy, industry and others). | Southeastern Europe | Western Europe | 0.78 | [0.34, 1.23] | < .001 |
| | Southeastern Europe | Southern Europe | 0.73 | [0.28, 1.18] | < .001 |
| | Central Europe | Western Europe | 0.43 | [0.06, 0.81] | .015 |
| | Southeastern Europe | Central Europe | 0.35 | [0.01, 0.69] | .042 |
| | Central Europe | Southern Europe | 0.38 | [0.00, 0.77] | .050 |
| Hospital pharmacy offers fewer opportunities for professional growth. | Southeastern Europe | Western Europe | 1.00 | [0.62, 1.38] | < .001 |
| | Central Europe | Western Europe | 0.51 | [0.20, 0.83] | < .001 |
| | Southeastern Europe | Central Europe | 0.49 | [0.18, 0.79] | < .001 |
| | Eastern Europe | Western Europe | 0.75 | [0.27, 1.23] | < .001 |
| | Southern Europe | Western Europe | 0.59 | [0.15, 1.04] | .003 |
| Hospital work is not flexible enough (working hours, shifts, less opportunity for remote working). | Southeastern Europe | Southern Europe | 0.57 | [0.15, 0.98] | .002 |
| | Southeastern Europe | Western Europe | 0.47 | [0.07, 0.86] | .013 |
| | Central Europe | Southern Europe | 0.38 | [0.03, 0.72] | .023 |

*Note.* Games–Howell comparisons following a significant Welch ANOVA; only pairs with $p < .05$ are listed.

**Table S4.11**
*Likelihood of Choosing and Overall Attractiveness of Hospital Pharmacy by Region of Study*

| | M (SD) | | | | | Welch ANOVA | | | | |
|---|---|---|---|---|---|---|---|---|---|---|
| Item | Central Europe | Eastern Europe | Southeastern Europe | Southern Europe | Western Europe | $F$ | $df2$ | $p$ | $\eta^2$ | $p$ *(K–W)* |
| Likelihood of choosing hospital pharmacy (1–10) | 6.64 (2.37) | 6.66 (2.00) | 5.68 (2.28) | 7.21 (2.58) | 7.23 (2.50) | 9.28 | 249.74 | < .001 | 0.041 | < .001 |
| Overall attractiveness of hospital pharmacy (1–10) | 7.02 (2.06) | 7.03 (1.99) | 6.54 (2.32) | 7.59 (2.14) | 7.00 (1.85) | 3.48 | 243.92 | .009 | 0.018 | .002 |

*Note.* Group sizes: Central Europe n = 425–430; Eastern Europe n = 62; Southeastern Europe n = 140–141; Southern Europe n = 112–117; Western Europe n = 118–120. Welch's one-way ANOVA with df1 = 4; $\eta^2$ from the standard sum-of-squares decomposition. p (K–W) = Kruskal–Wallis test as a sensitivity analysis.

**Table S4.12**

*Likelihood of Choosing and Overall Attractiveness of Hospital Pharmacy by Region of Study: Post-Hoc Comparisons*

| Item | Higher mean | Lower mean | Mean difference | 95% CI | $p$ |
|---|---|---|---|---|---|
| Likelihood of choosing hospital pharmacy (1–10) | Western Europe | Southeastern Europe | 1.55 | [0.73, 2.37] | < .001 |
| | Southern Europe | Southeastern Europe | 1.53 | [0.69, 2.37] | < .001 |
| | Central Europe | Southeastern Europe | 0.96 | [0.34, 1.57] | < .001 |
| | Eastern Europe | Southeastern Europe | 0.98 | [0.10, 1.86] | .021 |
| Overall attractiveness of hospital pharmacy (1–10) | Southern Europe | Southeastern Europe | 1.05 | [0.28, 1.83] | .002 |

*Note.* Games–Howell comparisons following a significant Welch ANOVA; only pairs with $p < .05$ are listed.

**Table S4.13**
*Consideration of a Hospital Pharmacy Career by Region of Study*

| | Mdn (M) | | | | | Kruskal–Wallis | | | | |
|---|---|---|---|---|---|---|---|---|---|---|
| Outcome | Central Europe | Eastern Europe | Southeastern Europe | Southern Europe | Western Europe | $n$ | $H$ | $df$ | $p$ | $ε^2$ |
| Consideration of a hospital pharmacy career (1–4; 'Not sure' excluded) | 3 (3.11) | 3 (3.06) | 3 (3.08) | 3 (3.24) | 4 (3.44) | 619 | 18.65 | 4 | < .001 | 0.030 |

*Note.* Scores are coded from the lowest (1) to the highest response category. Group sizes: Central Europe $n = 307$; Eastern Europe $n = 47$; Southeastern Europe $n = 79$; Southern Europe $n = 93$; Western Europe $n = 93$. $ε^2 = H / (N − 1)$.

**Table S4.14**

*Consideration of a Hospital Pharmacy Career by Region of Study: Post-Hoc Comparisons*

| Outcome | Higher mean rank | Lower mean rank | $z$ | $p$ *(Dunn)* | $p$ *(DSCF)* |
|---|---|---|---|---|---|
| Consideration of a hospital pharmacy career (1–4; 'Not sure' excluded) | Western Europe | Central Europe | 3.80 | .001 | .001 |
| | Western Europe | Southeastern Europe | 3.20 | .014 | .014 |
| | Western Europe | Eastern Europe | 3.08 | .021 | .012 |

*Note.* Pairwise comparisons following a significant Kruskal–Wallis test. p (Dunn) = Dunn's test with Bonferroni correction; p (DSCF) = Dwass–Steel–Critchlow–Fligner. Primary procedure: Dunn–Bonferroni. Pairs significant under either procedure are listed.

**Table S4.15**
*Regional Differences in Likelihood and Attractiveness Adjusted for Self-Rated Knowledge: Model Tests*

| Outcome | Model | Term | $n$ | $F$ | $df1$ | $df2$ | $p$ | $\eta^2p$ | $R^2$ |
|---|---|---|---|---|---|---|---|---|---|
| Likelihood of choosing hospital pharmacy | M0: region | Region | 870 | 9.28 | 4 | 865 | < .001 | 0.041 | 0.041 |
| | M1: region + knowledge | Region | 870 | 7.19 | 4 | 861 | < .001 | 0.033 | 0.140 |
| | | Self-rated knowledge (5 levels) | 870 | 25.71 | 4 | 861 | < .001 | 0.103 | |
| | M2: region × knowledge (linear) | Region | 870 | 7.60 | 4 | 860 | < .001 | 0.032 | 0.146 |
| | | Self-rated knowledge (linear) | 870 | 109.80 | 1 | 860 | < .001 | 0.102 | |
| | | Region × knowledge | 870 | 2.47 | 4 | 860 | .043 | 0.010 | |
| Overall attractiveness of hospital pharmacy | M0: region | Region | 857 | 3.48 | 4 | 852 | .008 | 0.018 | 0.018 |
| | M1: region + knowledge | Region | 857 | 3.74 | 4 | 848 | .005 | 0.019 | 0.080 |
| | | Self-rated knowledge (5 levels) | 857 | 14.04 | 4 | 848 | < .001 | 0.063 | |
| | M2: region × knowledge (linear) | Region | 857 | 3.82 | 4 | 847 | .004 | 0.018 | 0.082 |
| | | Self-rated knowledge (linear) | 857 | 58.04 | 1 | 847 | < .001 | 0.061 | |
| | | Region × knowledge | 857 | 1.32 | 4 | 847 | .260 | 0.005 | |

*Note.* Linear models; type II tests with HC3 heteroscedasticity-consistent standard errors; partial $\eta^2$ from type II sums of squares. Northern Europe and Southwestern Europe excluded, as in all regional analyses.

**Table S4.16**

*Differences From Southeastern Europe Before and After Adjustment for Self-Rated Knowledge*

| Outcome | Region | Model | Difference | 95% CI | p (Holm) | Gap remaining |
|---|---|---|---|---|---|---|
| Likelihood of choosing hospital pharmacy | Central Europe | Unadjusted | 0.96 | [0.40, 1.52] | < .001 | |
| | | Adjusted | 0.93 | [0.38, 1.48] | < .001 | 97% |
| | Eastern Europe | Unadjusted | 0.98 | [0.18, 1.78] | .002 | |
| | | Adjusted | 1.00 | [0.25, 1.75] | < .001 | 102% |
| | Southern Europe | Unadjusted | 1.53 | [0.76, 2.30] | < .001 | |
| | | Adjusted | 1.39 | [0.67, 2.11] | < .001 | 90% |
| | Western Europe | Unadjusted | 1.55 | [0.80, 2.30] | < .001 | |
| | | Adjusted | 1.15 | [0.42, 1.88] | < .001 | 74% |
| Overall attractiveness of hospital pharmacy | Central Europe | Unadjusted | 0.49 | [−0.07, 1.04] | .085 | |
| | | Adjusted | 0.46 | [−0.08, 1.01] | .102 | 95% |
| | Eastern Europe | Unadjusted | 0.50 | [−0.31, 1.30] | .151 | |
| | | Adjusted | 0.49 | [−0.27, 1.25] | .213 | 99% |
| | Southern Europe | Unadjusted | 1.05 | [0.35, 1.76] | < .001 | |
| | | Adjusted | 0.98 | [0.29, 1.67] | .002 | 93% |
| | Western Europe | Unadjusted | 0.46 | [−0.19, 1.12] | .151 | |
| | | Adjusted | 0.20 | [−0.44, 0.84] | .442 | 42% |

*Note.* Estimated marginal means of each region minus Southeastern Europe (points on the 1–10 scale), from M0 (unadjusted) and M1 (adjusted for self-rated knowledge); HC3 standard errors. p values Holm-adjusted across the four contrasts; the confidence intervals are Bonferroni-adjusted (emmeans does not apply the Holm method to intervals). Gap remaining = adjusted / unadjusted difference.

**Table S4.17**
*Importance of Career-Choice Drivers by Gender*

| | M (SD) | | | | | | |
|---|---|---|---|---|---|---|---|
| Item | Female | Male | $t$ | $df$ | $p$ | $d$ | $p$ *(M–W)* |
| Personal interests and passions | 4.53 (0.77) | 4.36 (0.87) | 2.49 | 313.46 | .013 | 0.21 | .004 |
| Skills and abilities | 4.37 (0.80) | 4.26 (0.84) | 1.59 | 332.29 | .114 | 0.13 | .078 |
| Job market demand | 3.99 (0.97) | 3.80 (1.02) | 2.31 | 328.71 | .021 | 0.19 | .019 |
| Economic factors | 4.30 (0.86) | 4.26 (0.87) | 0.61 | 339.26 | .543 | 0.05 | .560 |
| Educational opportunities | 3.82 (1.10) | 3.71 (1.10) | 1.30 | 343.54 | .195 | 0.10 | .153 |
| Influence of family and peers | 2.50 (1.27) | 2.50 (1.40) | −0.01 | 320.29 | .995 | −0.00 | .692 |
| Work–life balance | 4.25 (0.91) | 4.07 (0.98) | 2.39 | 324.82 | .018 | 0.20 | .011 |
| Social impact and values | 4.14 (0.93) | 3.95 (1.02) | 2.40 | 321.06 | .017 | 0.20 | .017 |
| Career advancement opportunities | 4.11 (0.96) | 4.18 (0.85) | −0.98 | 383.10 | .326 | −0.07 | .630 |
| Working conditions | 4.40 (0.80) | 4.18 (0.88) | 3.25 | 321.84 | .001 | 0.27 | < .001 |

*Note.* Group sizes: Female $n = 673$; Male $n = 208$. Welch's t-test; d = Cohen's d (pooled SD; Female − Male). p (M–W) = Mann–Whitney U test as a sensitivity analysis. Respondents answering 'Other / Do not wish to specify' were excluded.

**Table S4.18**
*Importance of Motivators Specific to Hospital Pharmacy by Gender*

| | M (SD) | | | | | | |
| --- | --- | --- | --- | --- | --- | --- | --- |
| Item | Female | Male | $t$ | $df$ | $p$ | $d$ | $p$ *(M–W)* |
| Diverse work activities within the hospital pharmacy | 4.14 (0.89) | 4.10 (0.86) | 0.58 | 349.84 | .562 | 0.05 | .398 |
| Opportunity to work directly with other healthcare professionals and multi-professional teams | 4.22 (0.94) | 4.12 (1.07) | 1.19 | 304.73 | .235 | 0.10 | .418 |
| Access to modern technology and pharmaceuticals | 4.18 (0.93) | 4.15 (1.00) | 0.39 | 321.60 | .695 | 0.03 | .907 |
| Professional growth, the opportunity to specialise and further education | 4.36 (0.88) | 4.25 (0.90) | 1.48 | 329.46 | .140 | 0.12 | .086 |
| Job stability | 4.49 (0.79) | 4.32 (0.81) | 2.63 | 331.46 | .009 | 0.21 | .002 |
| Opportunity to influence patient care | 4.35 (0.90) | 4.09 (1.00) | 3.24 | 307.41 | .001 | 0.27 | < .001 |
| Salary | 4.17 (0.96) | 4.17 (1.01) | 0.05 | 326.78 | .962 | 0.00 | .832 |
| Work environment in the hospital | 4.21 (0.97) | 3.95 (1.13) | 3.01 | 294.35 | .003 | 0.26 | .003 |

*Note.* Group sizes: Female n = 665–666; Male n = 201–205. Welch's t-test; d = Cohen's d (pooled SD; Female − Male). p (M–W) = Mann–Whitney U test as a sensitivity analysis. Respondents answering 'Other / Do not wish to specify' were excluded.

**Table S4.19**
*Agreement With Disincentive Statements by Gender*

| | M (SD) | | | | | | |
|---|---|---|---|---|---|---|---|
| Item | Female | Male | $t$ | $df$ | $p$ | $d$ | $p$ *(M–W)* |
| I do not have enough information about what the job of a hospital pharmacist entails. | 3.08 (1.25) | 3.11 (1.24) | −0.26 | 346.65 | .792 | −0.02 | .840 |
| I feel inadequately prepared for the practical demands of hospital pharmacy. | 3.30 (1.14) | 3.15 (1.20) | 1.54 | 331.63 | .124 | 0.13 | .113 |
| The residency programme/specialisation programme is too demanding and/or too difficult to enroll in. | 3.00 (1.10) | 3.00 (1.05) | 0.00 | 356.34 | 1.000 | 0.00 | .964 |
| I do not see a clear career pathway/progression path in the hospital pharmacy sector. | 2.62 (1.18) | 2.95 (1.20) | −3.43 | 338.59 | < .001 | −0.28 | < .001 |
| I do not see access to the patient and clinical activities of a hospital pharmacist. | 2.63 (1.17) | 2.76 (1.21) | −1.38 | 336.95 | .168 | −0.11 | .182 |
| Working in a hospital is too stressful. | 3.01 (1.14) | 3.19 (1.17) | −1.96 | 338.26 | .051 | −0.16 | .043 |
| The pay in hospital pharmacies is inadequate. | 3.28 (1.11) | 3.42 (1.19) | −1.57 | 327.20 | .118 | −0.13 | .135 |
| I prefer to work in other pharmacy sectors (community pharmacy, industry and others). | 3.05 (1.31) | 3.14 (1.35) | −0.82 | 336.33 | .413 | −0.07 | .360 |
| Hospital pharmacy offers fewer opportunities for professional growth. | 2.69 (1.19) | 2.90 (1.25) | −2.13 | 330.62 | .034 | −0.17 | .028 |
| Hospital work is not flexible enough (working hours, shifts, less opportunity for remote working). | 3.20 (1.15) | 3.37 (1.17) | −1.82 | 339.20 | .069 | −0.15 | .076 |

*Note.* Group sizes: Female $n = 673$; Male $n = 208$. Welch's t-test; d = Cohen's d (pooled SD; Female − Male). p (M–W) = Mann–Whitney U test as a sensitivity analysis. Respondents answering 'Other / Do not wish to specify' were excluded.

**Table S4.20**
*Likelihood of Choosing and Overall Attractiveness of Hospital Pharmacy by Gender*

| | M (SD) | | | | | | |
| --- | --- | --- | --- | --- | --- | --- | --- |
| Item | Female | Male | $t$ | $df$ | $p$ | $d$ | *p (M–W)* |
| Likelihood of choosing hospital pharmacy (1–10) | 6.67 (2.40) | 6.57 (2.51) | 0.48 | 331.95 | .630 | 0.04 | .679 |
| Overall attractiveness of hospital pharmacy (1–10) | 7.02 (2.13) | 6.99 (2.01) | 0.24 | 354.32 | .812 | 0.02 | .738 |

*Note.* Group sizes: Female n = 664–673; Male n = 204–208. Welch's t-test; d = Cohen's d (pooled SD; Female − Male). p (M–W) = Mann–Whitney U test as a sensitivity analysis. Respondents answering 'Other / Do not wish to specify' were excluded.

**Table S4.21**
*Consideration of a Hospital Pharmacy Career by Gender*

| | Mdn (M) | | | | | | |
|---|---|---|---|---|---|---|---|
| Outcome | Female | Male | $n$ | $U$ | $z$ | $p$ | $r$ |
| Consideration of a hospital pharmacy career (1–4; 'Not sure' excluded) | 3 (3.19) | 3 (3.13) | 627 | 34327.0 | 0.71 | .475 | 0.03 |

*Note.* Scores are coded from the lowest (1) to the highest response category. Group sizes: Female $n = 478$; Male $n = 149$. Mann–Whitney U test; $r = |z| / \sqrt{N}$.

**Table S4.22**
*Omnibus Tests by Year of Study*

| Outcome | $n$ | Result | |
|---|---|---|---|
| Personal interests and passions | 883 | $F(6, 258.15) = 0.71, p = .639, \eta^2 = 0.005$ | |
| Skills and abilities | 883 | $F(6, 264.42) = 1.48, p = .184, \eta^2 = 0.010$ | |
| Job market demand | 883 | $F(6, 258.46) = 1.03, p = .408, \eta^2 = 0.007$ | |
| Economic factors | 883 | $F(6, 259.25) = 1.38, p = .225, \eta^2 = 0.008$ | |
| Educational opportunities | 883 | $F(6, 259.12) = 2.01, p = .065, \eta^2 = 0.016$ | |
| Influence of family and peers | 883 | $F(6, 259.66) = 1.27, p = .273, \eta^2 = 0.008$ | |
| Work–life balance | 883 | $F(6, 262.72) = 1.19, p = .313, \eta^2 = 0.008$ | |
| Social impact and values | 883 | $F(6, 263.29) = 0.92, p = .483, \eta^2 = 0.006$ | |
| Career advancement opportunities | 883 | $F(6, 258.46) = 1.55, p = .161, \eta^2 = 0.012$ | |
| Working conditions | 883 | $F(6, 258.26) = 0.89, p = .504, \eta^2 = 0.006$ | |
| Diverse work activities within the hospital pharmacy | 873 | $F(6, 258.13) = 0.97, p = .445, \eta^2 = 0.006$ | |
| Opportunity to work directly with other healthcare professionals and multi-professional teams | 871 | $F(6, 262.63) = 0.39, p = .883, \eta^2 = 0.003$ | |
| Access to modern technology and pharmaceuticals | 873 | $F(6, 259.49) = 1.59, p = .150, \eta^2 = 0.010$ | |
| Professional growth, the opportunity to specialise and further education | 871 | $F(6, 257.12) = 2.04, p = .061, \eta^2 = 0.018$ | |
| Job stability | 873 | $F(6, 258.24) = 1.43, p = .202, \eta^2 = 0.011$ | |
| Opportunity to influence patient care | 869 | $F(6, 257.92) = 1.64, p = .136, \eta^2 = 0.011$ | |
| Salary | 873 | $F(6, 257.84) = 1.01, p = .418, \eta^2 = 0.007$ | |
| Work environment in the hospital | 869 | $F(6, 257.77) = 1.14, p = .341, \eta^2 = 0.009$ | |
| I do not have enough information about what the job of a hospital pharmacist entails. | 883 | $F(6, 260.17) = 8.01, p < .001, \eta^2 = 0.051$ | * |
| I feel inadequately prepared for the practical demands of hospital pharmacy. | 883 | $F(6, 260.35) = 1.21, p = .302, \eta^2 = 0.009$ | |

| Outcome | *n* | Result | |
| --- | --- | --- | --- |
| The residency programme/specialisation programme is too demanding and/or too difficult to enroll in. | 883 | $F(6, 259.77) = 1.53, p = .168, \eta^2 = 0.012$ | |
| I do not see a clear career pathway/progression path in the hospital pharmacy sector. | 883 | $F(6, 257.92) = 0.57, p = .756, \eta^2 = 0.004$ | |
| I do not see access to the patient and clinical activities of a hospital pharmacist. | 883 | $F(6, 260.02) = 1.24, p = .286, \eta^2 = 0.008$ | |
| Working in a hospital is too stressful. | 883 | $F(6, 258.35) = 1.11, p = .360, \eta^2 = 0.007$ | |
| The pay in hospital pharmacies is inadequate. | 883 | $F(6, 258.26) = 0.55, p = .767, \eta^2 = 0.005$ | |
| I prefer to work in other pharmacy sectors (community pharmacy, industry and others). | 883 | $F(6, 257.39) = 1.99, p = .067, \eta^2 = 0.015$ | |
| Hospital pharmacy offers fewer opportunities for professional growth. | 883 | $F(6, 260.92) = 1.17, p = .323, \eta^2 = 0.008$ | |
| Hospital work is not flexible enough (working hours, shifts, less opportunity for remote working). | 883 | $F(6, 259.83) = 1.42, p = .206, \eta^2 = 0.010$ | |
| Likelihood of choosing hospital pharmacy (1–10) | 883 | $F(6, 256.88) = 3.20, p = .005, \eta^2 = 0.026$ | * |
| Overall attractiveness of hospital pharmacy (1–10) | 870 | $F(6, 256.13) = 1.29, p = .261, \eta^2 = 0.010$ | |
| Consideration of a hospital pharmacy career (1–4; 'Not sure' excluded) | 629 | $H(6) = 12.61, p = .050, \varepsilon^2 = 0.020$ | * |

*Note.* Welch's ANOVA for rating items, Kruskal–Wallis test for consideration; * $p < .05$. Seven groups (1st year to graduates). Self-rated knowledge and information are reported in the companion paper.

**Table S4.23**
*Software*

| Software | Version | Used for | Reference |
| --- | --- | --- | --- |
| R (stats) | 4.6.1 | Data preparation and all analyses; Welch's ANOVA, Kruskal–Wallis, Mann–Whitney, Wilcoxon and t-tests (package stats); Games–Howell and Dunn's tests implemented in the project code | 1 |
| afex | 1.5-1 | One-way repeated-measures ANOVA with the Greenhouse–Geisser correction | 2 |
| PMCMRplus | 1.9.12 | Dwass–Steel–Critchlow–Fligner pairwise comparisons | 3 |
| multcompView | 0.1-12 | Homogeneous subsets of items (compact letter display, Table S4.1) | 4 |
| car | 3.1-5 | Type II tests with HC3 standard errors in the models adjusted for self-rated knowledge | 5 |
| sandwich | 3.1-3 | HC3 covariance matrix for the estimated marginal means | 6 |
| emmeans | 2.0.4 | Estimated marginal means and contrasts between regions | 7 |
| tidyverse | 2.0.0 | Data handling | 8 |
| ggplot2 | 4.0.3 | Figures | 9 |
| patchwork | 1.3.2 | Figures (combining panels) | 10 |
| flextable | 0.10.1 | Tables | 11 |
| officer | 0.7.6 | Word documents of the tables | 12 |
| renv | 1.3.1 | Recording of package versions (renv.lock) | 13 |

*Note.* Versions as installed for this run and recorded in renv.lock in the OSF deposit (https://doi.org/10.17605/OSF.IO/GB69H). Reference = number in the list below the table.
