## Supplementary file 5. Countries of study and student mobility for "Attracting the next generation of hospital pharmacists: a cross-sectional survey of pharmacy students’ career intentions, motivators and barriers in 35 European countries"

**Table S5.1**
*Countries of Study by Region*

| Region | Country of study | $n$ | % |
| --- | --- | --- | --- |
| Central Europe (n = 430) | Czechia | 184 | 21 |
| | Hungary | 153 | 17 |
| | Slovenia | 38 | 4 |
| | Slovakia | 33 | 4 |
| | Poland | 13 | 1 |
| | Austria | 5 | 1 |
| | Germany | 2 | <1 |
| | Switzerland | 2 | <1 |
| Eastern Europe (n = 62) | Latvia | 39 | 4 |
| | Estonia | 18 | 2 |
| | Belarus | 1 | <1 |
| | Georgia | 1 | <1 |
| | Lithuania | 1 | <1 |
| | Moldova | 1 | <1 |
| | Ukraine | 1 | <1 |
| Northern Europe* (n = 2) | Sweden | 2 | <1 |
| Southeastern Europe (n = 141) | Bosnia and Herzegovina | 42 | 5 |
| | North Macedonia | 26 | 3 |
| | Croatia | 23 | 3 |
| | Serbia | 20 | 2 |

| Region | Country of study | *n* | % |
| --- | --- | --- | --- |
| | Turkey | 12 | 1 |
| | Romania | 10 | 1 |
| | Bulgaria | 7 | 1 |
| | Albania | 1 | <1 |
| Southern Europe (n = 117) | Italy | 108 | 12 |
| | Greece | 5 | 1 |
| | Cyprus | 3 | <1 |
| | Malta | 1 | <1 |
| Southwestern Europe* (n = 11) | Spain | 6 | 1 |
| | Portugal | 5 | 1 |
| Western Europe (n = 120) | United Kingdom | 72 | 8 |
| | Netherlands | 21 | 2 |
| | France | 19 | 2 |
| | Ireland | 6 | 1 |
| | Belgium | 2 | <1 |

*Note.* 35 countries of study in 7 regions (N = 883). Percentages of all respondents. Country of study, not country of origin. Regions follow the classification formerly used by the CIA World Factbook (Central Intelligence Agency. The World Factbook. Washington, DC: CIA; discontinued on 4 February 2026. Archived copy: https://web.archive.org/web/20260103000011/https://www.cia.gov/the-world-factbook/). Cyprus and Georgia, which the Factbook did not list under Europe, were assigned to Southern and Eastern Europe by the authors. * Excluded from regional comparisons because of small numbers (Northern Europe, n = 2; Southwestern Europe, n = 11).

**Table S5.2**
*Respondents Studying Outside Their Country of Origin*

| Country of origin | Country of study | $n$ | % |
| --- | --- | --- | --- |
| Slovakia | Czechia | 44 | 34 |
| Ireland | United Kingdom | 33 | 26 |
| Other country (not offered in the questionnaire) | Czechia | 7 | 5 |
| Other country (not offered in the questionnaire) | United Kingdom | 6 | 5 |
| Other country (not offered in the questionnaire) | Italy | 3 | 2 |
| Other country (not offered in the questionnaire) | Spain | 3 | 2 |
| Serbia | Bosnia and Herzegovina | 3 | 2 |
| Other combinations (23) | | 29 | 23 |
| Total | | 128 | 100 |

*Note.* 128 of 883 respondents (14%) studied outside their country of origin. Percentages of the respondents studying abroad. Combinations of countries with fewer than 3 respondents are pooled (number of combinations in brackets).

**Table S5.3**
*Country of Study Versus Country of Origin*

| Country | Studying in the country | of whom from another country | Originating from the country | of whom studying in another country | Net balance |
| --- | --- | --- | --- | --- | --- |
| Czechia | 184 | 53 | 131 | 0 | +53 |
| United Kingdom | 72 | 40 | 32 | 0 | +40 |
| Italy | 108 | 10 | 98 | 0 | +10 |
| Hungary | 153 | 4 | 150 | 1 | +3 |
| Spain | 6 | 3 | 3 | 0 | +3 |
| Bosnia and Herzegovina | 42 | 3 | 43 | 4 | −1 |
| Serbia | 20 | 3 | 21 | 4 | −1 |
| Croatia | 23 | 2 | 26 | 5 | −3 |
| Germany | 2 | 0 | 5 | 3 | −3 |
| Ukraine | 1 | 0 | 5 | 4 | −4 |
| Ireland | 6 | 0 | 39 | 33 | −33 |
| Slovakia | 33 | 1 | 76 | 44 | −43 |
| Other countries (12) | 114 | 9 | 112 | 7 | +2 |

*Note.* Countries with at least 3 respondents studying in the country from abroad or studying abroad from the country; the other countries are pooled (number of countries in brackets). Net balance = studying in the country − originating from the country. 23 respondents came from a country not offered in the questionnaire and are not listed as a country of origin.
