## Supplementary material for "Attracting the next generation of hospital pharmacists: a cross-sectional survey of pharmacy students’ career intentions, motivators and barriers in 35 European countries": STROBE checklist

### Research checklist. STROBE statement – checklist for cross-sectional studies

Attracting the next generation of hospital pharmacists: a cross-sectional survey of pharmacy students’ career intentions, motivators and barriers in 35 European countries. Checklist: Strengthening the Reporting of Observational Studies in Epidemiology (STROBE) statement, cross-sectional studies (von Elm E, et al. Lancet 2007;370:1453–7, doi:10.1016/S0140-6736(07)61602-X). Item descriptions are abbreviated; the full wording is in the original checklist. Page numbers refer to the main document (manuscript file); the section is given in brackets. The survey-specific CROSS checklist is provided as online supplementary file 2.

| Item | Checklist item (abbreviated) | Page (section) | How it is addressed |
| --- | --- | --- | --- |
| **Title and abstract** | | | |
| 1a | Indicate the study's design with a commonly used term in the title or the abstract | 1 (Title; Abstract, Methods) | Title: "…a cross-sectional survey of pharmacy students’ career intentions, motivators and barriers in 35 European countries"; abstract: "Cross-sectional online survey…". |
| 1b | Provide an informative and balanced summary of what was done and what was found | 1–2 (Abstract) | Structured abstract (Objectives, Methods, Results, Conclusions) with sample size, main proportions, means and effect sizes. |
| **Introduction** | | | |
| 2 | Background and rationale for the investigation | 2–3 (Introduction) | Workforce capacity as the main constraint on hospital pharmacy services; the profession attributes weak recruitment to low awareness among students; existing studies are single-country and do not analyse hospital pharmacy or Europe separately. |
| 3 | Specific objectives, including any prespecified hypotheses | 3 (Introduction, last paragraph) | Proportion considering hospital pharmacy; motivators specific to hospital pharmacy; barriers; association between self-rated knowledge and interest; regional differences. The study was descriptive; no formal hypotheses were prespecified. |
| **Methods** | | | |
| 4 | Present key elements of study design early in the paper | 3 (Methods – Design and setting) | Cross-sectional, multinational online survey conducted jointly by EAHP and EPSA. |
| 5 | Setting, locations and relevant dates, including periods of recruitment and data collection | 3 (Methods – Design and setting; Participants and recruitment) | Pharmacy students in European countries, reached through EPSA member associations, EPSA channels and events and national and local student associations; online questionnaire in English (Jotform); data collected from 21 April 2025 to 8 January 2026. |
| 6a | Eligibility criteria, and the sources and methods of selection of participants | 3–4 (Methods – Participants and recruitment; Grouping variables) | Pharmacy students at European universities and pharmacists within 2 years of graduation; eligibility defined by the country of study, nationality not restricted; self-selected convenience sample; test record and one repeated submission removed. |
| 7 | Clearly define all outcomes, exposures, predictors, potential confounders and effect modifiers | 3–4 (Methods – Questionnaire; Grouping variables) | Outcomes: consideration of a hospital pharmacy career (ordinal), likelihood of choosing it and its attractiveness (1–10), importance of eight motivators and ten general career drivers (1–5), agreement with ten barriers (1–5). Predictors and grouping variables: self-rated knowledge of the role (five levels), region and country of study, gender, year of study. Self-rated knowledge was the only adjustment variable (regional models). |
| 8 | Sources of data and details of methods of assessment; comparability of assessment methods if there is more than one group | 3 (Methods – Questionnaire); online supplementary file 1 | Self-reported answers to one online questionnaire developed by an international expert panel and pretested; the same English version was used in all countries; full questionnaire in online supplementary file 1. |
| 9 | Describe any efforts to address potential sources of bias | 3–4 (Methods – Participants and recruitment; Grouping variables; | Anonymous participation without incentives; records checked for duplicates; comparisons by country of study; small regions and countries excluded from comparisons; Welch's tests |

| Item | Checklist item (abbreviated) | Page (section) | How it is addressed |
| --- | --- | --- | --- |
| | | Statistical analysis); 7 (Discussion – Strengths and limitations) | for unbalanced groups; self-selection, possible overrepresentation of interested students and country imbalance discussed as limitations, with whole-sample percentages described as upper-bound estimates. |
| 10 | Explain how the study size was arrived at | 3 (Methods – Participants and recruitment) | No sample size was calculated in advance; all valid responses received during the survey period were analysed (N=883). |
| 11 | Explain how quantitative variables were handled; which groupings were chosen and why | 3–4 (Methods – Grouping variables; Statistical analysis) | Rating scales treated as quasi-interval; consideration and knowledge treated as ordinal, with "Not sure" excluded from ordinal tests; regions after the classification formerly used by the CIA World Factbook (all countries by region in online supplementary file 5); Northern and Southwestern Europe excluded because of small numbers; country comparisons limited to countries with at least 30 respondents. |
| 12a | Describe all statistical methods, including those used to control for confounding | 4 (Methods – Statistical analysis) | Welch's t-test and Welch's ANOVA with Games–Howell post-hoc tests; Mann–Whitney and Kruskal–Wallis tests with Dunn–Bonferroni comparisons; repeated-measures ANOVA (Greenhouse–Geisser) with Holm-adjusted paired t-tests; Spearman's rho; linear regression of likelihood and attractiveness on region adjusted for self-rated knowledge (HC3 robust standard errors); effect sizes d, $\eta^2$, partial $\eta^2$ and $\varepsilon^2$. |
| 12b | Describe any methods used to examine subgroups and interactions | 4 (Methods – Statistical analysis); online supplementary files 3 and 4 | Comparisons by gender, year of study, region and country of study; region × knowledge interaction tested in the adjusted models (online supplementary file 4, exploratory). |
| 12c | Explain how missing data were addressed | 4 (Methods – Statistical analysis) | Missing answers were not imputed; each analysis used all respondents who answered the items concerned (for repeated measures, every item of the block). |
| 12d | If applicable, describe analytical methods taking account of sampling strategy | 4 (Methods – Statistical analysis) | Convenience sample without sampling frame; no weighting was applied. |
| 12e | Describe any sensitivity analyses | 4 (Methods – Statistical analysis) | Every parametric comparison was repeated with a non-parametric counterpart (Mann–Whitney, Kruskal–Wallis or Wilcoxon signed-rank tests; Dwass–Steel–Critchlow–Fligner pairwise comparisons). |
| **Results** | | | |
| 13a | Report numbers of individuals at each stage of the study | 3 (Methods – Participants and recruitment); 4 (Results – Sample); 10 (Table 3); online supplementary file 3 | Test record and one repeated submission removed; 883 respondents analysed; 870 in the regional comparisons (group sizes in Table 3); 669 in the country comparisons (Table S3.1). |
| 13b | Give reasons for non-participation at each stage | 7 (Discussion – Strengths and limitations) | Not available for an open survey link; a response rate cannot be computed, which is stated as a limitation. |
| 13c | Consider use of a flow diagram | 3 (Methods – Participants and recruitment); 4 (Results – Sample) | No flow diagram; the few exclusions are stated in the text. |
| 14a | Give characteristics of study participants and information on exposures and potential confounders | 4–5 (Results – Sample; Knowledge of the profession and interest); 7–8 (Table 1); online supplementary file 5 | Gender, age, year of study, membership of student organisations, region and country of study and study abroad (Table 1, online supplementary file 5); distribution of self-rated knowledge (Results). |
| 14b | Indicate number of participants with | 8–9 (Table 2); online | Number of respondents per item given in Table 2 (869–883) and in the supplementary |

| Item | Checklist item (abbreviated) | Page (section) | How it is addressed |
| --- | --- | --- | --- |
| | missing data for each variable of interest | supplementary files 3 and 4 | tables; 858 answered all eight motivators. |
| 15 | Report numbers of outcome events or summary measures | 4–5 (Results – Interest in a hospital pharmacy career); 8–10 (Tables 2 and 3); 11 (Figure 1 legend) | Consideration with numbers and percentages (503 considering, 254 unsure, 126 not); means of likelihood, attractiveness, motivators, drivers and barriers. |
| 16a | Give unadjusted estimates and, if applicable, confounder-adjusted estimates and their precision (eg, 95% CI); make clear which confounders were adjusted for and why | 4–5 (Results); 8–10 (Tables 2 and 3); 11 (Figure 3 legend); online supplementary file 4 | Means with 95% CI, test statistics, p values and effect sizes; regional differences in likelihood and attractiveness before and after adjustment for self-rated knowledge (online supplementary file 4); knowledge was chosen as the variable most strongly associated with interest. |
| 16b | Report category boundaries when continuous variables were categorised | 7–8 (Table 1) | Age groups shown in Table 1; no other continuous variable was categorised. |
| 16c | If relevant, consider translating estimates of relative risk into absolute risk | Not applicable | Not applicable (no relative risks estimated). |
| 17 | Report other analyses done, eg analyses of subgroups and interactions, and sensitivity analyses | 4–5 (Results); online supplementary files 3 and 4 | Gender differences; differences between items within each block; country comparisons (online supplementary file 3); year of study and knowledge-adjusted models (online supplementary file 4); non-parametric tests changed the conclusion of 6 of 56 regional and country comparisons, none concerning a barrier, likelihood or attractiveness. |
| **Discussion** | | | |
| 18 | Summarise key results with reference to study objectives | 6 (Discussion – Principal findings) | Proportion considering hospital pharmacy, main barriers and motivators, association with self-rated knowledge, regional differences. |
| 19 | Discuss limitations, taking into account sources of potential bias or imprecision; discuss both direction and magnitude of any potential bias | 7 (Discussion – Strengths and limitations) | Self-selection (likely overrepresentation of interested students, so whole-sample percentages are upper-bound estimates), unknown response rate, country imbalance, excluded regions, questionnaire not psychometrically validated, self-rated knowledge, cross-sectional design, no preregistration of the analyses, multiplicity, small effects, response styles. |
| 20 | Give a cautious overall interpretation considering objectives, limitations, multiplicity of analyses, results from similar studies and other relevant evidence | 6–7 (Discussion – Unknown rather than unattractive; What deters students; Regional picture; Strengths and limitations) | Findings compared with student surveys from Ireland and Serbia, studies of early career exposure and hospital rotations, and specialty choice in medicine; reverse direction between knowledge and interest discussed; small regional and gender effects reported as tendencies; longitudinal and intervention studies proposed. |
| 21 | Discuss the generalisability (external validity) of the study results | 6–7 (Discussion – Unknown rather than unattractive; Regional picture; Strengths and limitations) | Upper-bound percentages from a self-selected sample; regional means hide country differences; national data should guide national action. |
| **Other information** | | | |
| 22 | Source of funding and role of the funders for the present study | 11 (Statements – Funding) | Charles University (project SVV 260 785); the funder had no role in the design, data collection, analysis, interpretation, writing or the decision to publish; limited administrative support from the EAHP office. |
